# Monosomy 7 delineates a primitive acute myeloid leukemia with adverse prognosis and responsiveness to epigenetic therapy

**DOI:** 10.64898/2026.12.01.26369379

**Authors:** Reza Ghamsari, Jessica M. Salmon, Chong Chyn Chua, Lara Bakker, Changqing Wang, Tom Reuvekamp, Michelle Jahja, Natasha S. Anstee, Jafar S. Jabbari, Devendra Hiwase, Anoop Enjeti, Ashish Bajel, Giovanna Pomilio, Veronique Litalien, Marloes van Luik, Andrew C. Perkins, Rachel M. Koldej, David Ritchie, Hamid Alinejad-Rokny, Peter J.M. Valk, Bob Löwenberg, Gert J. Ossenkoppele, David C. de Leeuw, John Reynolds, Matthew E. Ritchie, Andrew H. Wei, Rachel Thijssen

**Author notes:** Corresponding authors: R. Thijssen, and A. H. Wei. Contributed equally to the research and share joint first authorship (Reza Ghamsari, Jessica M. Salmon, Chong Chyn Chua, Lara Bakker). Contributed equally to the research (Changqing Wang, Tom Reuvekamp). Joint senior authors (Matthew E. Ritchie, Andrew H. Wei, Rachel Thijssen).

## Abstract

Although monosomy 7 in acute myeloid leukemia (AML) is associated with therapy resistance and adverse prognosis, the mechanism remains poorly understood. Here we show that monosomy 7, unlike del(7q), confers adverse prognosis independent of *TP53* mutation and complex karyotype. To investigate the basis of this resistance, we performed paired single-nuclei RNA and ATAC- sequencing of diagnostic AML samples. Monosomy 7 AML is characterized by an epigenetically remodeled multipotent progenitor (MPP)-like state with reduced AP-1 regulatory activity. These cells exhibit reduced expression of *STK17A* and *NT5C3A*, which conferred resistance to both cytotoxic and venetoclax-based therapy. Histone deacetylase inhibitors (HDACi) restored apoptotic priming, induced AP-1-associated regulatory programs and sensitized primary AML cells to venetoclax independent of monosomy 7 and *TP53* alterations. In a clinical trial conducted in older unfit patients with AML, including monosomy 7, responses were observed in the majority that received low-dose cytarabine, venetoclax and the HDACi pracinostat, with durable remissions in the absence of transplantation in some cases. Single-cell longitudinal studies demonstrated persistence of monosomy 7 MPP-like cells following venetoclax-based therapy alone, whereas addition of an HDACi resulted in a reduction of MPP-like cells, linking epigenetic remodeling to clinical response and therapeutic vulnerability of monosomy 7 AML.

## Introduction

Acute myeloid leukemia (AML) is a hematopoietic malignancy characterized by accumulation of immature myeloid cells in the bone marrow and blood. It results from a diverse range of genetic and epigenetic alterations, leading to malignant transformation of myeloid stem and progenitor cells^1^. Intensive chemotherapy for AML has been the standard therapy for decades, with prognosis determined by a range of cytogenetic and molecular risk factors ^2–3^. For older patients, recent addition of the BCL2 inhibitor venetoclax has improved outcomes in combination with hypomethylating agents or low-dose cytarabine. For patients with adverse risk, cures are rare, as most succumb to relapse.^4^ Despite the established benefits of allogeneic hematopoietic cell transplantation (HCT), durable outcomes are limited by challenges in achieving a sustained response to initial AML therapy^5^.

Chromosome 7 aberrations, most commonly monosomy 7 (−7) or deletions of its long arm [del(7q)] are present in approximately 10% of newly diagnosed AML^6^. Based on intensive chemotherapy outcomes, the European LeukaemiaNet (ELN) and U.S. National Comprehensive Cancer Network categorize monosomy 7, but not del(7q), as adverse risk^7^. The molecular basis for adverse prognosis linked to presence of monosomy 7 is unknown. As monosomy 7 is often accompanied by *TP53* mutation or complex karyotype (CK), it remains unclear whether adverse prognosis is independently related to monosomy 7, or just a reflection of the co-occurrence of these additional factors.

In the current work, we show that monosomy 7, but not del(7q), confers poor prognosis in AML among patients treated with both intensive chemotherapy and venetoclax-based therapy. Using a single-cell multiome approach (RNA+ATAC), we show that monosomy 7 is associated with an immature phenotype, with the most prominent epigenetic remodeling occurring within the multipotent progenitor (MPP)-like cells, characterized by reduced AP-1 regulatory activity. Although immature AML cells are generally considered susceptible to venetoclax, longitudinal single-cell analyses reveal persistence of MPP-like cells during venetoclax-based treatment. We further identified the chromosome 7 genes *STK17A* and *NT5C3A* as contributors to therapy resistance and show that histone deacetylase inhibitors (HDACi) induce apoptosis and AP-1-associated regulatory programs in monosomy 7 AML cells. Finally, in a phase 1b clinical trial, we show that the HDAC inhibitor pracinostat, combined with venetoclax and low-dose cytarabine, was feasible and active in patients with monosomy 7-related AML, depleting MPP-like cells and producing durable responses in a proportion of elderly patients considered unfit for intensive chemotherapy.

## Results

*Monosomy 7 is associated with poor prognosis independent of TP53 aberrations or complex karyotype* From a cohort of 2,084 patients treated with intensive chemotherapy on HOVON-SAKK AML clinical trials^8–14^, 131 patients had monosomy 7 and 77 had del(7q) abnormalities (**Fig. 1**). The presence of either monosomy 7 or del(7q) was largely mutually exclusive (**Fig. 1C**). *TP53* mutation co-occurred in 46% and 38% of patients, whereas CK was co-present in 67% and 57% of cases with monosomy 7 or del(7q), respectively. Patients with monosomy 7 had inferior prognosis compared to patients without chromosome 7 loss (median OS 9.1 vs 39.1 months), even in the absence of TP53 or CK abnormalities (**Fig. 1A,B**). Outcomes were poorest in patients with monosomy 7 co-occurring with mutant *TP53* and/or CK, indicating that these abnormalities have additive adverse effects, whereas monosomy 7 alone remained sufficient to define a high-risk subgroup. In contrast, del(7q) did not confer an adverse prognosis, unless either TP53 or CK abnormalities were present. The poor outcome associated with monosomy 7 was not explained by the presence of other recurring adverse risk AML abnormalities (**Fig. 1C**). These findings establish AML with monosomy 7 as a biologically distinct, high-risk subtype, with an adverse prognosis independent of *TP53* dysfunction or complex karyotype (CK), but further compounded by the presence of either abnormality.

**Fig. 1:**
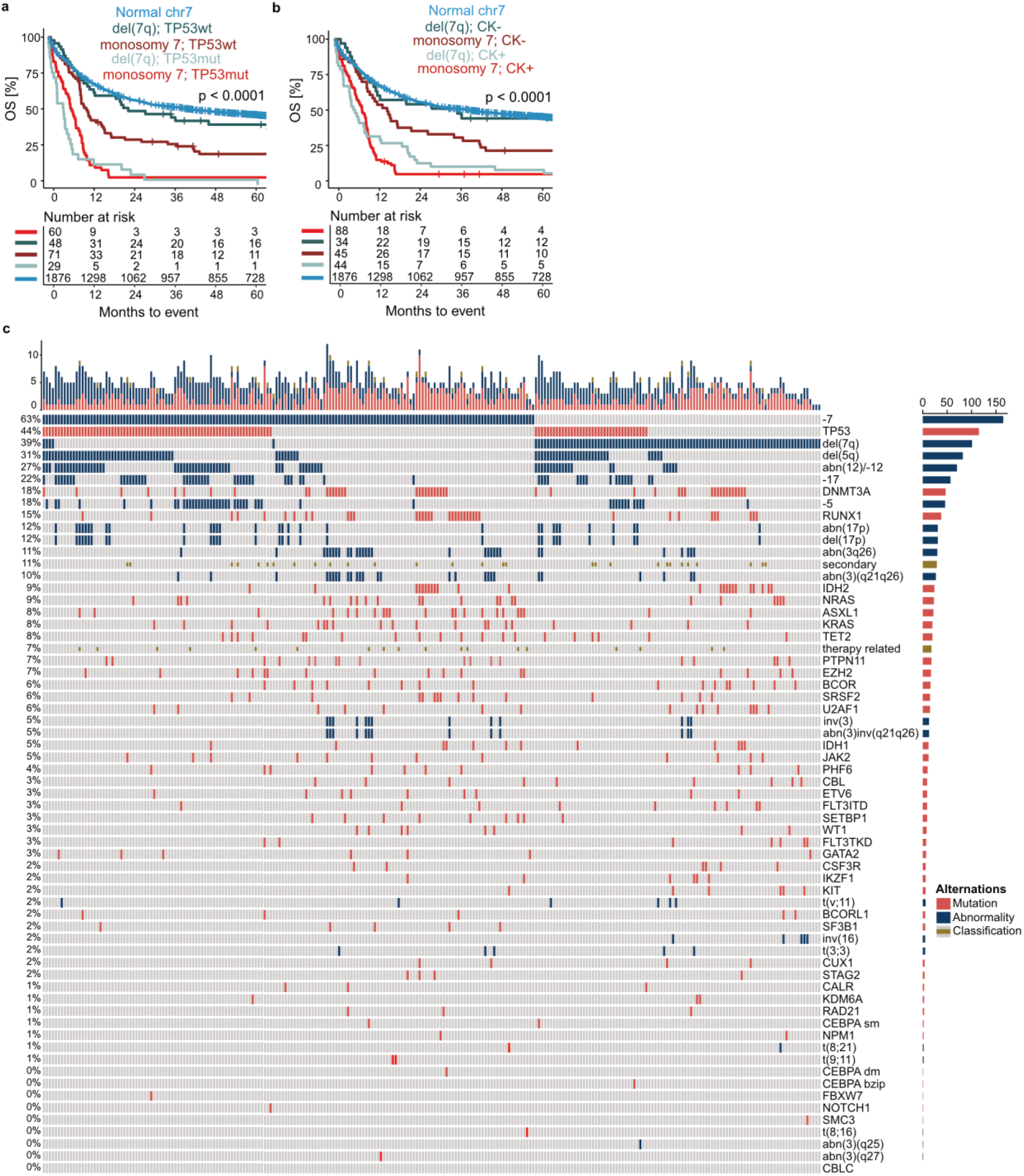
Monosomy 7 is associated with poor prognosis independent of TP53 mutation or complex karyotype. **a,b,** Kaplan–Meier curves showing overall survival (OS) of AML patients treated with standard 7+3 chemotherapy from the HOVON-SAKK trials (*n* = 2,084), stratified by chromosome 7 status, TP53 mutation, or complex karyotype (CK). **a,** OS comparison among patients with normal chromosome 7 (blue, *n* = 1,876), del(7q) with wild-type TP53 (dark teal, *n* = 48), monosomy 7 with wild-type TP53 (dark red, *n* = 71), del(7q) with TP53 mutation (light teal, *n* = 29) and monosomy 7 with TP53 mutation (red, *n* = 60). **b,** OS in patients without TP53 mutation, stratified by CK status. Groups include normal chr7 (blue, *n* = 1,876), del(7q) without CK (dark teal, *n* = 34), monosomy 7 without CK (dark red, *n* = 45), del(7q) with CK (light teal, *n* = 44) and monosomy 7 with CK (red, *n* =88). **c,** Oncoprint showing the mutational and cytogenetic landscape of patients with either monosomy 7 or del(7q), excluding those with normal chromosome 7 (total *n* = 208). Each column represents one patient; each row corresponds to a gene or chromosomal event. Red indicates mutation, blue indicates chromosomal abnormality and light brown for classification features. Top bar chart shows the number of alterations per patient; right bar chart shows the frequency of each alteration across the cohort.

### Monosomy 7 is associated with a primitive transcriptional cell state program

To investigate whether monosomy 7 establishes a distinct epigenetic and transcriptional program that underlies therapy resistance, we performed paired single-nuclei (sn) RNA and ATAC sequencing (10x Multiome) on 13 diagnostic AML bone marrow samples, including six patients with monosomy 7, two with del(7q), and five with normal chromosome 7 karyotype. To focus attention on molecular features specific to chromosome 7, cases lacking concurrent *TP53* variants were selected for study (**Supplementary Table S1**). Publicly available multiome data^15^ from nine healthy donor (HD) bone marrow samples were integrated as a baseline reference to support data integration, clustering, annotation, and interpretation of disease-associated alterations (**Fig. 2A**). Following preprocessing and quality control, we constructed an atlas of 130,875 AML hematopoietic cells by sequentially integrating chromatin accessibility and transcriptome data through weighted nearest-neighbour (WNN) analysis for cross-modal integration and Harmony for batch correction (**Fig. 2B**). Cell populations were annotated using automated tools followed by manual curation based on visualization of canonical marker genes, differential marker gene analysis (**Supplementary Table S2**), and hierarchical lineage relationships. Chromosome 7 ATAC-seq peak proportions exhibited a bimodal distribution that clearly distinguished monosomy 7 from disomic cells, with monosomy 7 samples showing marked depletion in myeloid and progenitor populations, whereas del(7q) samples maintained normal coverage across all lineages (**Fig. 2C**). Given the limited number of del(7q) samples available and the clear clinical differences between monosomy 7 and del(7q), del(7q) samples were grouped with samples harboring normal chromosome 7 for downstream analysis. Focusing on the myeloid compartment, a marked expansion of immature progenitor cells was observed in monosomy 7 AML compared to healthy bone marrow (**Fig. 2D**). This enrichment was consistently observed across all monosomy 7 samples and was characterized by a marked expansion of MPP-like cells, together with a small increase of CMP-like cells (**Extended Data Fig. S1A**). Non-monosomy 7 AML also displayed an immature cellular composition relative to healthy bone marrow, therefore the increase in progenitor populations alone could not explain the distinct biology associated with monosomy 7.

**Fig. 2:**
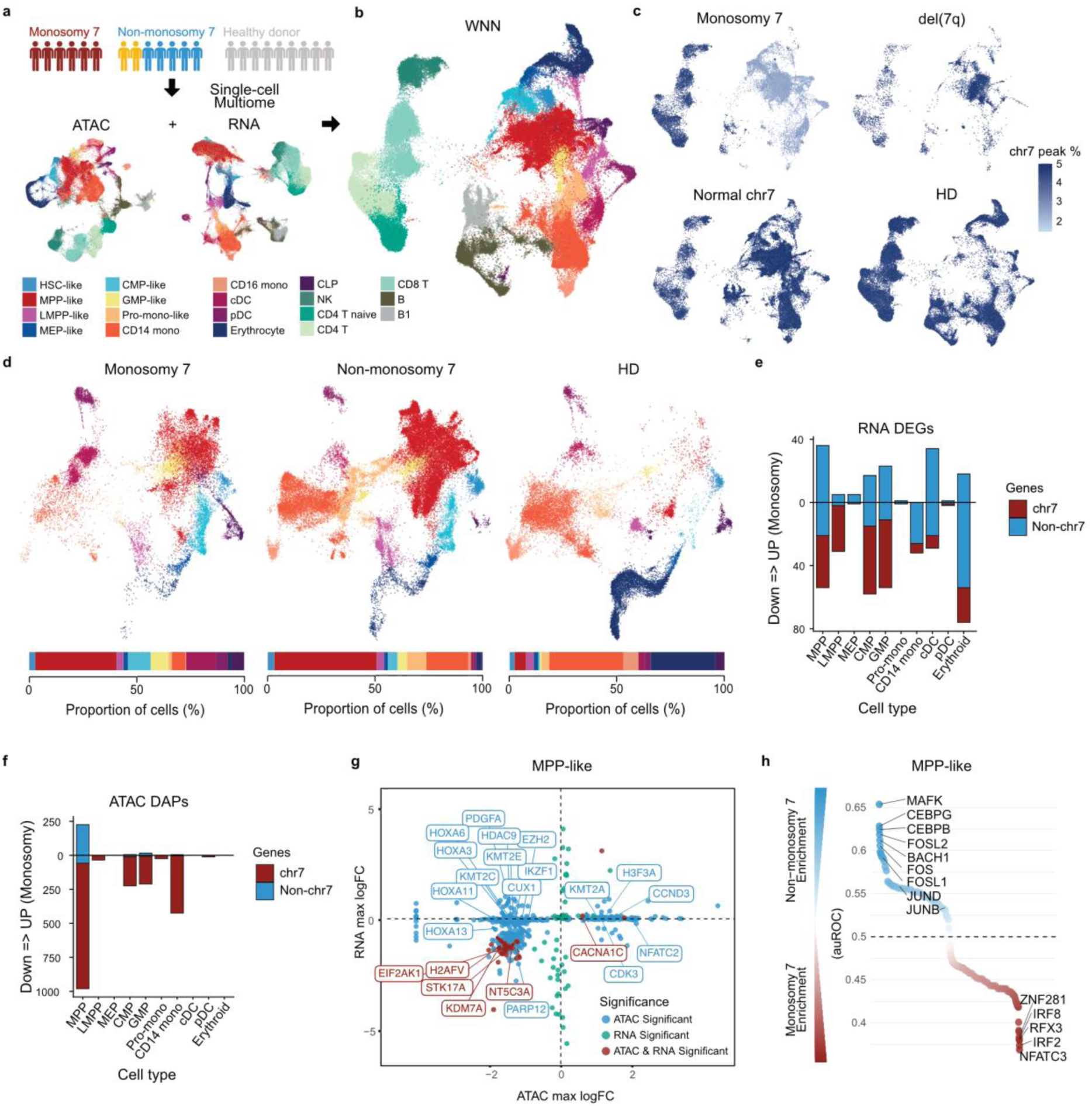
Monosomy 7 AML progenitor cells display distinct transcriptional and epigenetic programs linked to drug resistance. **a,** Schematic of single-nuclei (sn) multiome profiling (paired RNA-seq and ATAC-seq) performed on diagnostic AML bone marrow samples harboring monosomy 7 (red), del(7q) (yellow) or normal chromosome 7 (chr7) (blue) and healthy donor (HD) controls (grey). **b,** UMAP embedding of 138,870 high-quality nuclei across AML and HD samples following weighted nearest neighbor (WNN) integration. **c,** Chromosome 7 peak coverage from snATAC-seq data projected onto the WNN UMAP for monosomy 7 (top left), del(7q) (top right), normal chr7 (bottom left), and HD (bottom right) samples. Color intensity indicates chr7 peak percentage coverage. **d,** UMAP showing the myeloid states in monosomy 7, non-monosomy 7 AML, and HD samples. Bar graph under the UMAP indicates the proportion of cells. **e-f,** Diverging stacked barplots showing the number of significantly differentially expressed genes (DEGs; **e**) and differentially accessible peaks (DAPs; **f**) per cell type. Features upregulated in monosomy 7 are shown above zero, and downregulated features are shown below zero. Bars are subdivided into chromosome 7-derived features (Chr7, red) and features from all other chromosomes (blue). Only features passing the adjusted-*p*-value < 0.05 threshold are shown. **g,** RNA versus ATAC integration plot for differentially expressed and accessible genes in MPP-like cells. Red: significant for both expressed and accessible genes; blue: significant for accessible genes; green: significant for expressed genes. **h,** Rank plot of transcription factor (TF) candidates integrating RNA expression and chromVAR motif accessibility in monosomy 7 versus non-monosomy 7 MPP-like cells.

To determine whether monosomy 7 establishes a unique regulatory program within leukemic progenitors, we quantified differentially expressed genes (DEGs) and differentially accessible peaks (DAPs) between monosomy 7 and non-monosomy 7 AML within each myeloid cell state. DEGs were observed across multiple progenitor populations and largely reflected chromosome 7 haploinsufficiency (**Fig. 2E**). In contrast, DAPs outside chromosome 7 were most pronounced in MPP-like cells, indicating that widespread epigenetic remodeling is a defining feature of this progenitor population rather than a general consequence of chromosome 7 loss (**Fig. 2F-G, Supplementary Tables S3-4**). To determine whether more subtle regulatory changes were shared across progenitor populations, we integrated chromatin accessibility with transcription factor (TF) expression by calculating a joint separability metric based on the mean AUROC across RNA and motif analyses. MPP-like cells exhibited the greatest number of differentially enriched TFs, identifying this compartment as the principal site of transcriptional and epigenetic divergence between monosomy 7 and non-monosomy 7 AML (**Fig. 2H, Extended Data Fig. S1B**). Within MPP-like cells, monosomy 7 was characterized by reduced activity of several transcription factors involved in myeloid differentiation and progenitor cell regulation, including MAF bZIP transcription factor K (MAFK), members of the CCAAT/enhancer-binding protein *(CEBP)* family and activator protein 1 (AP-1) complex members *FOSL2, FOS, FOSL1, JUND,* and *JUNB* (**Fig. 2H**)^16,17^. Interestingly, reduced AP-1-family and MAFK activity was already evident in HSC-like cells and remained consistently reduced across LMPP-, MEP-, and CMP-like populations (**Extended Data Fig. S1B**), indicating that impaired myeloid differentiation is established early during hematopoietic differentiation and represents a fundamental feature of monosomy 7 rather than a consequence of MPP expansion alone.

### Monosomy 7 progenitors are resistant to venetoclax-based therapy

Given that venetoclax preferentially targets immature AML populations^18^, we next investigated whether the epigenetically remodeled MPP-like cells in monosomy 7 AML was effectively eliminated during venetoclax-based therapy. We performed serial single-multiome sequencing on longitudinal bone marrow samples from three patients with monosomy 7 AML who were treated with venetoclax and low-dose cytarabine (LDAC). To support a better characterization of AML cells, single-cell Rapid Capture Hybridization sequencing (RaCH-seq^19^) was incorporated to genotype single cells from bone marrow samples collected at screening and at the end of cycle 1 following venetoclax-based therapy (EOC1). Across three representative monosomy 7 cases (AM10, AM11, AM12), the overall bone marrow cellular composition changed minimally after treatment (**Fig. 3A,C,E**). UMAP projections of single-nuclei transcriptomes demonstrated that MPP-like populations persisted after venetoclax-based therapy, with retained loss of chromosome 7 (**Fig. 3B,D,F**). While AM10 showed a modest reduction in MPP-like cells, there was no evidence of clonal skewing or selective expansion of any mutation-bearing clone after EOC1 (**Extended Data Fig. S2A**). Notably, all three patients failed to achieve remission following venetoclax-based therapy, consistent with the persistence of the monosomy 7-associated MPP-like compartment. To validate these observations in an independent clinical cohort, we evaluated outcomes of 137 patients with relapsed/refractory AML treated with venetoclax and hypomethylating agents^20^. Monosomy 7 remained associated with inferior overall survival independent of *TP53* mutation status (**Fig. 3G,H and Extended Data Fig. S2B**).

**Fig. 3:**
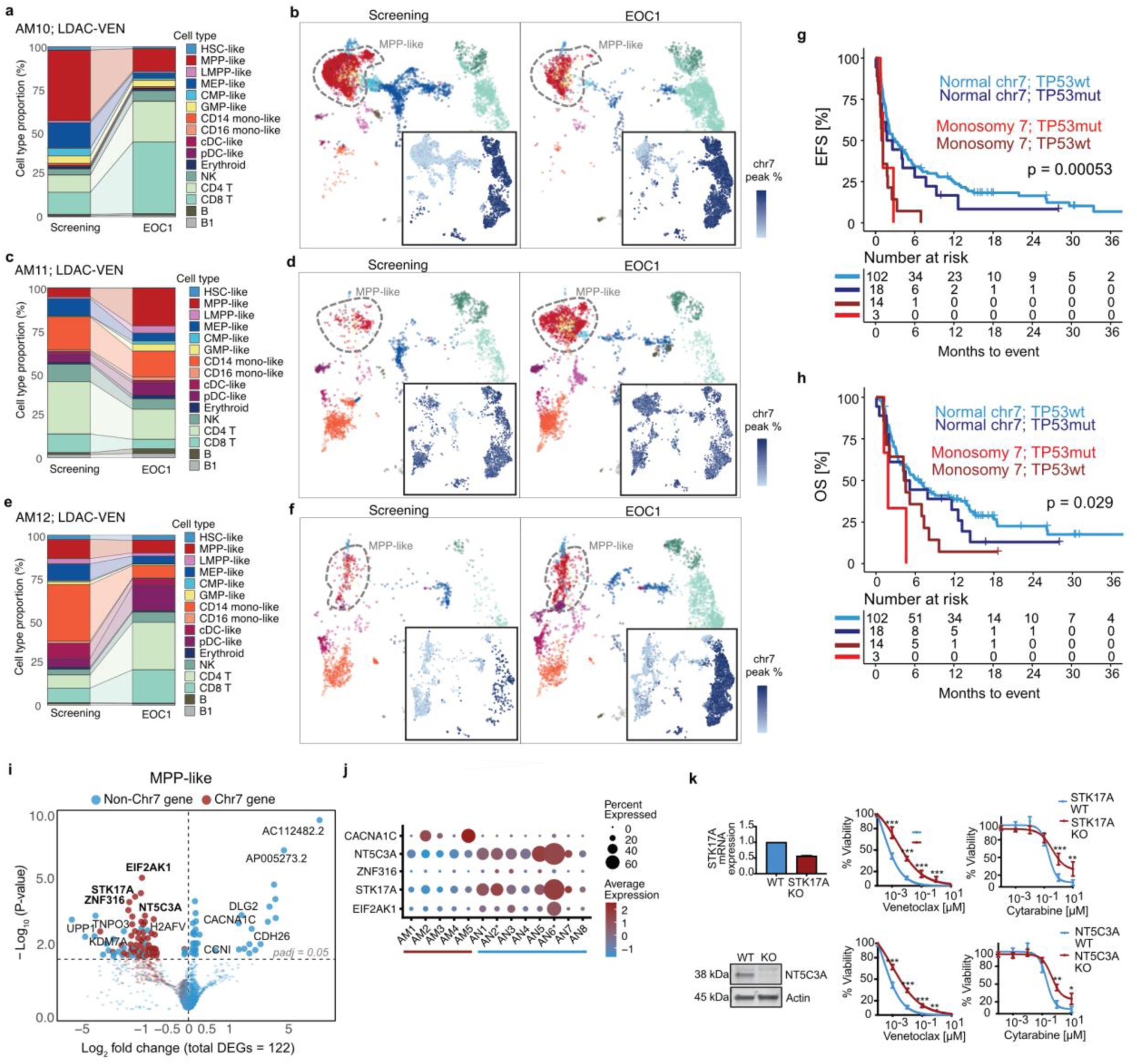
Monosomy 7 MPP-like cells persist after venetoclax-based therapy. **a,c,e**, Stacked bar plots showing single-cell composition of bone marrow from three representative monosomy 7 AML patients (AM10, AM11, AM12) at screening and end of cycle 1 (EOC1) on low dose cytarabine and venetoclax (LDAC-VEN). **b,d,f**, UMAP projections of single-nuclei transcriptomes at screening and EOC1 for the same patients. Insets highlight snATAC-seq-derived chromosome 7 peak coverage (blue gradient) demonstrates chromosome 7 loss across time points. **g-h,** Kaplan-Meier survival analyses of relapsed/refractory AML patients (*n* = 137) treated with venetoclax plus hypomethylating agents (HMA), stratified by chromosome 7 and TP53 mutation status. **g,** Event-free survival (EFS) among patients with normal chr7 and wild-type TP53 (light blue, *n* = 102), normal chr7 with TP53 mutation (dark blue, *n* = 18), monosomy 7 with wild-type TP53 (dark red, *n* = 14), and monosomy 7 with TP53 mutation (light red, *n* = 3). **h,** Overall survival (OS) for the same patient groups as in (g). **i**, Volcano plot of differentially expressed genes (DEGs; FDR<0.05) in MPP-like cells between monosomy 7 and non-monosomy 7 AML. Chromosome 7 genes are highlighted in red. **j,** Dot plot showing differential expression of selected genes across monosomy 7 (AM1-5) and non-monosomy 7 (AN1-8) samples. Dot size reflects the percentage of cells expressing each gene, and color intensity represents normalized expression levels. **k,** qPCR confirming CRISPR/Cas9 knockout of *STK17A* and western blot confirming knockout of *NT5C3A* in venetoclax-sensitive MV4:11 cells. Dose-response curves of the cell lines STK17A WT/KO (top) and NT5C3A WT/KO (bottom) treated with increasing concentrations of venetoclax for 24 h (0-10 μM) or cytarabine for 48 h (0-10 μM). Data shown are means ± SD of ≥3 independent experiments. ∗*P* < .05; ∗∗*P* < .01; ∗∗∗*P* < .001, paired Student *t* test.

### Monosomy 7 is associated with cytotoxic drug resistance

Having established persistence of the epigenetically remodeled MPP compartment during venetoclax therapy, we next sought to identify chromosome 7 genes that functionally contribute to this resistant phenotype. Pseudo bulk analysis of snRNA-seq data revealed lineage-specific DEGs distinguishing monosomy 7 from non-monosomy 7 AML cells (**Supplementary Table S3**). We focused on chromosome 7 located genes that were differentially lost in MPP-like cells from patients with monosomy 7 (AM1-5) (**Fig. 3I**). These included *STK17A*, *NT5C3A*, *ZNF316* and *EIF2AK1*, highlighting their potential functional relevance. The monosomy 7-associated genes consistently downregulated across multiple progenitor states (MPP-, LMPP- and CMP-like populations) included *STK17A* (7p13) and *NT5C3A* (7p14.3), both reported to be regulators of cellular stress and survival^21,22^ (**Fig. 3I-J, Extended Data Fig. S3A**). This pattern was not observed in cases with del(7q) (AN2 and AN6) (**Fig. 3J**). To functionally validate the role of these candidate chromosome 7 genes in mediating drug resistance, *STK17A*, *NT5C3A, ZNF316* and *EIF2AK1* were individually deleted from the venetoclax-sensitive cell line MV4;11 AML using CRISPR/Cas9-technology. Resistance to both venetoclax and cytarabine were only observed in cells lacking *STK17A* or *NT5C3A* (**Fig. 3K**). In contrast, deletion of *ZNF316* or *EIF2AK1* had no impact on cytarabine, nor venetoclax sensitivity (**Extended Data Fig. S3B,D)**. Long-term exposure over a 2-week period confirmed that *STK17A* and *NT5C3A* deficiency conferred a competitive advantage to AML cells placed under selective therapeutic pressure to either venetoclax or cytarabine **(Extended Data Fig. S3C,E**). These findings support the role of these genes as functional mediators of the therapy-resistant progenitor phenotype associated with monosomy 7 AML.

### HDAC inhibition sensitizes AML cells to venetoclax

Having established that monosomy 7 AML is characterized by an epigenetically remodeled MPP-like cell state that persists during venetoclax-based therapy, we next sought therapeutic strategies capable of targeting this resistant progenitor program. Given the widespread chromatin remodeling observed in monosomy 7 MPP-like cells, we hypothesized that these leukemias might exhibit selective vulnerabilities to epigenetic therapies. We therefore performed an unbiased screen of an 918-compound epigenetic library in two monosomy 7 AML cell lines (UOC-M1 and FKH-1) to identify compounds capable of inducing more than 50% cell death in both cell lines (**Fig. 4A**). Among the top hits were pan-histone deacetylase (HDAC) inhibitors, including panobinostat and pracinostat, which demonstrated potent dose-dependent killing in both cell lines (**Fig. 4A, Extended Data Fig. S4A**). Broad sensitivity to panobinostat was confirmed across a panel of seven other AML cell lines, outperforming venetoclax and the MCL1-inhibitor S63845 (**Extended Data Fig. S4B**). Given the persistence of monosomy 7 progenitor cells during venetoclax-based therapy, we next tested whether HDAC inhibition could enhance sensitivity to BCL2 inhibition. We explored panobinostat or pracinostat alone or in combination with venetoclax in 81 primary AML patient samples with defined chromosome 7 and *TP53* status. Although most AML samples displayed limited sensitivity to single agent administration, combination therapy was superior (**Fig. 4B**). A subset of samples (highlighted in blue) remained resistant to the combination (IC₅₀ > 100 nM), without clear correlation to mutation profile, cytogenetic status or treatment history (**Extended Data Fig. S5**). Importantly, monosomy 7 samples were sensitive to combined BCL2 and HDAC inhibition, including cases harboring concurrent *TP53* abnormalities (**Fig. 4C, Extended Data Fig. S4C**). Panobinostat, alone or combined with venetoclax, increased caspase 3/7 activity, while the pan-caspase inhibitor Q-VD-OPh rescued cell viability, confirming caspase-dependent apoptosis (**Fig. 4D**).

**Fig. 4:**
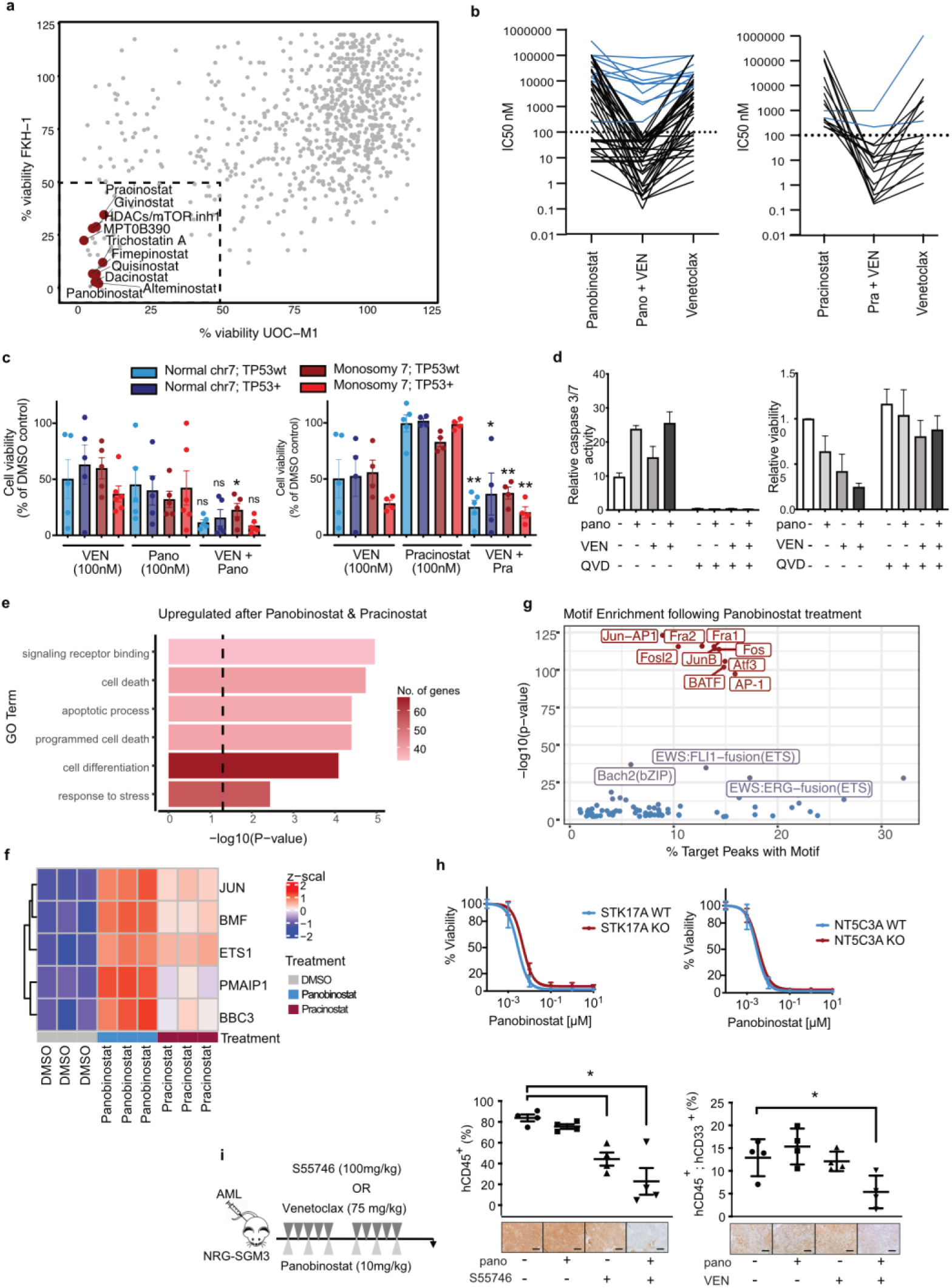
HDAC inhibitors sensitize AML cells to venetoclax via apoptosis. **a,** Scatterplot showing cell viability of two monosomy 7 AML cell lines (UOC-M1 and FKH-1) treated with an epigenetic compound library (918 compounds). Each dot represents an individual compound. Dashed lines indicate the 50% viability threshold in both cell lines, with selected HDAC inhibitors highlighted in red. **b,** IC50 values (μM) for 81 (left) and 17 (right) primary AML samples treated with panobinostat + venetoclax or pracinostat + venetoclax, respectively, at a 1:1 ratio. Cell viability was assessed by flow cytometry after 48 h. Blue lines indicate IC50 < 100 nM for the combination. **c,** Viability of primary AML samples treated with venetoclax (100 nM), HDACi (panobinostat or pracinostat; 100nM), or their combination for 48 hours. Samples are color-coded by TP53 and chromosome 7 status. . ∗*P* < .05; ∗∗*P* < .01, one-way ANOVA. **d,** Primary AML cells were treated with HDACi, VEN, and the caspase inhibitor Q-VD-OPh (QVD), alone or in combination. Caspase 3/7 activation and cell viability determined by flow cytometry (SytoxBlue negative) were measured after 48 h. *n* = 2. **e,** Bulk RNA-seq analysis of UOC-M1 cells treated with HDACi. Bar plots show significantly upregulated Gene Ontology (GO) pathways (adjusted P < 0.05). **f,** Heatmap showing relative expression (z-score) of selected genes significantly upregulated following HDAC inhibition in UOC-M1 cells. Columns represent individual replicates of DMSO-, panobinostat- or pracinostat-treated cells. **g,** Transcription factor motif enrichment analysis of genomic regions gaining chromatin accessibility following panobinostat treatment of UOC-M1 cells. Each dot represents an individual motif, plotted according to the percentage of target peaks containing the motif (x-axis) and enrichment significance (−log₁₀(*P* value), y-axis). The most significantly enriched motifs are highlighted in red. **h,** Dose-response curves of *STK17A* and *NT5C3A* knockout (KO; red) versus wild-type (WT; blue) MV4:11 cells treated with panobinostat (0-10 μM, 24 h). Cell viability was assessed by CellTiter-Glo. Data shown are means ± SD of 3 independent experiments. Results were not significant based on paired Student *t* test. **i,** Schematic of 2-week treatment schedule in patient-derived xenograft (PDX) models. AML 01-307-2014: treated with panobinostat + S55746 (left). AML 02-013-2016: treated with panobinostat + venetoclax (right). Flow cytometric analysis of bone marrow showing hCD45⁺ cell proportions. For 02-013-2016, hCD33⁺ was used to restrict analysis to leukemic myeloid cells due to donor T-cell (hCD3⁺) expansion. Bottom: hCD45 immunohistochemistry in sternal bone marrow. Images were acquired at 400× magnification using a Nikon Optiphot-2 microscope and Axiocam MRc5 camera (Zeiss), processed with AxioVision. n = 4 mice per group; data are mean ± s.d.; \**P* < 0.05. Scale bar, 100 μm.

To explore mechanisms underlying HDACi-mediated venetoclax sensitization, we performed bulk RNA-seq and ATAC-seq following panobinostat or pracinostat treatment of UOC-M1 cells. Both compounds induced extensive transcriptional changes, with a substantial overlap in differentially expressed genes (**Extended Data Fig. S4D**). RNA-seq revealed significant enrichment of cell death and apoptotic pathways, accompanied by upregulation of pro-apoptotic genes, including *PMAIP1* (NOXA), *BBC3* (PUMA) and *BMF* (**Fig. 4E-F, Extended Data Fig. S4E**). Interestingly, ATAC-seq revealed increased accessibility of AP-1-associated motifs following panobinostat treatment (**Fig. 4G, Extended Data Fig. S4F**). Consistent with these findings, HDAC inhibition significantly increased expression of the transcriptional regulators *JUN* and *ETS1* (**Fig. 4F**), accompanied by enrichment of AP-1-associated transcriptional signatures following both panobinostat and pracinostat treatment (**Extended Data Fig. S4G**). Notably, reduced AP-1-associated regulatory activity was a prominent feature of monosomy 7 progenitors at diagnosis (**Fig. 2H**). Together, these findings suggest that HDAC inhibition induces apoptotic programs while remodeling AP-1-associated regulatory networks altered in monosomy 7 AML.

To determine whether HDAC inhibition could overcome resistance associated with individual chromosome 7 genes, we additionally assessed panobinostat and pracinostat in *STK17A*- and *NT5C3A*-deficient AML cells. Sensitivity to both HDAC inhibitors was retained following loss of either gene (**Fig. 4H, Extended Data Fig. S4H**), indicating that the activity of HDAC inhibition was not dependent on these chromosome 7 chemotherapy and venetoclax-associated resistance mechanisms. Moreover, an independent drug screen using isogenic *TP53*-wild-type and *TP53*-deficient AML cells demonstrated retained HDAC inhibitor activity following *TP53* loss (**Extended Data Fig. S4I**), supporting activity across genetically heterogeneous high-risk AML.

To validate our findings *in vivo*, we employed two patient-derived xenograft (PDX) models. Mice were treated with panobinostat, either venetoclax or S55746 (BCL2 antagonists), or the combination. After two weeks, combined HDAC and BCL2 inhibition led to a significant reduction in leukemic burden in the bone marrow, as assessed by flow cytometry and immunohistochemistry, across models with distinct mutational and cytogenetic profiles (**Fig. 4I, Extended Data Fig. S4J**). These findings identify HDAC inhibitors as potent sensitizers to venetoclax, independent of TP53 and candidate chromosome 7 resistance mechanisms, with potential therapeutic utility for high-risk subgroups, including patients with monosomy 7 and/or *TP53* abnormalities.

### Clinical effects of pracinostat in combination with venetoclax

To investigate the clinical feasibility of HDAC inhibition in combination with venetoclax, a phase 1b/2 study (ALLG AMLM25) was conducted in older patients ≥60 years with newly diagnosed adverse karyotype AML considered unfit for intensive chemotherapy. Patients with adverse karyotype were allocated to treatment with low-dose cytarabine (LDAC) in combination with venetoclax and pracinostat (LDAC-VEN-PRAC) (**Extended Data Fig. S6A**). In the dose-finding phase (n = 14), no dose-limiting toxicities were observed in the three dose levels evaluated and the recommended phase 2 dose (RP2D) was declared at the highest dose level tested (LDAC 20 mg/m² subcutaneously on days 1-10, venetoclax 600 mg orally daily on days 1–28 after venetoclax dose ramp-up in cycle 1, and pracinostat 60 mg orally thrice weekly from day 10-28). A total of 27 patients were subsequently randomized in a 2:1 ratio to LDAC-VEN-PRAC (n=18) versus LDAC-VEN alone (n=9).

A total of 41 patients, with median age 75 years (range, 61-84) initiated therapy (32 LDAC-VEN-PRAC and 9 LDAC-VEN). The poor risk profile of this population was evident in that secondary AML was present in 50% vs 44%, monosomy 7 in 28% vs 44% and *TP53* aberrations in 56% vs 22% in those allocated to LDAC-VEN-PRAC versus LDAC-VEN, respectively (**Supplementary Table S6**). Thirty-day mortality was 6%, comprising one death unrelated to study therapy and three due to progressive AML. The triplet combination was well tolerated, with mainly gastrointestinal related adverse events reported with nausea (57%), diarrhea (50%), vomiting (36%), and dysgeusia (21%). Grade 3 febrile neutropenia was reported in 43%.

Overall response rate among 32 patients receiving LDAC-VEN-PRAC was 50%; 25% complete remission (CR), 16% CR with incomplete or partial hematologic recovery (CRi/CRh), 6% partial response (PR) and 3% morphologic leukemia-free state (MLFS)(**Fig. 5A; Supplementary Table S6, Extended Data Fig. S6B**). In contrast, in the LDAC-VEN cohort (n = 9), only 22% patients achieved CR, with no additional responses observed (**Supplementary Table S6, Extended Data Fig. S6C**). Given the persistence of monosomy 7 progenitor cells observed in patients refractory to LDAC-VEN (**Fig. 3A-F**), we specifically examined clinical responses in patients with monosomy 7. Overall response rate among the 9 patients with monosomy 7 treated with LDAC-VEN-PRAC was 56% (5/9): 1 achieved MLFS and 4 achieved CR, including AM02 and AM01, resulting in durable remissions extending beyond 3 and 4 years, respectively (**Fig. 5A**). Marked reductions in bone marrow blast burden were observed following treatment, including near-complete blast clearance in several patients after the first treatment cycle (**Fig. 5B**). In contrast, all 4 monosomy 7 patients treated with LDAC-VEN were refractory, with persistent bone marrow disease after the first treatment cycle (**Fig. 5A-C**). These results indicate that addition of the HDAC inhibitor pracinostat to LDAC-venetoclax was safe and active in patients with monosomy 7 AML, despite poor venetoclax sensitivity in the absence of an HDAC inhibitor.

**Fig. 5:**
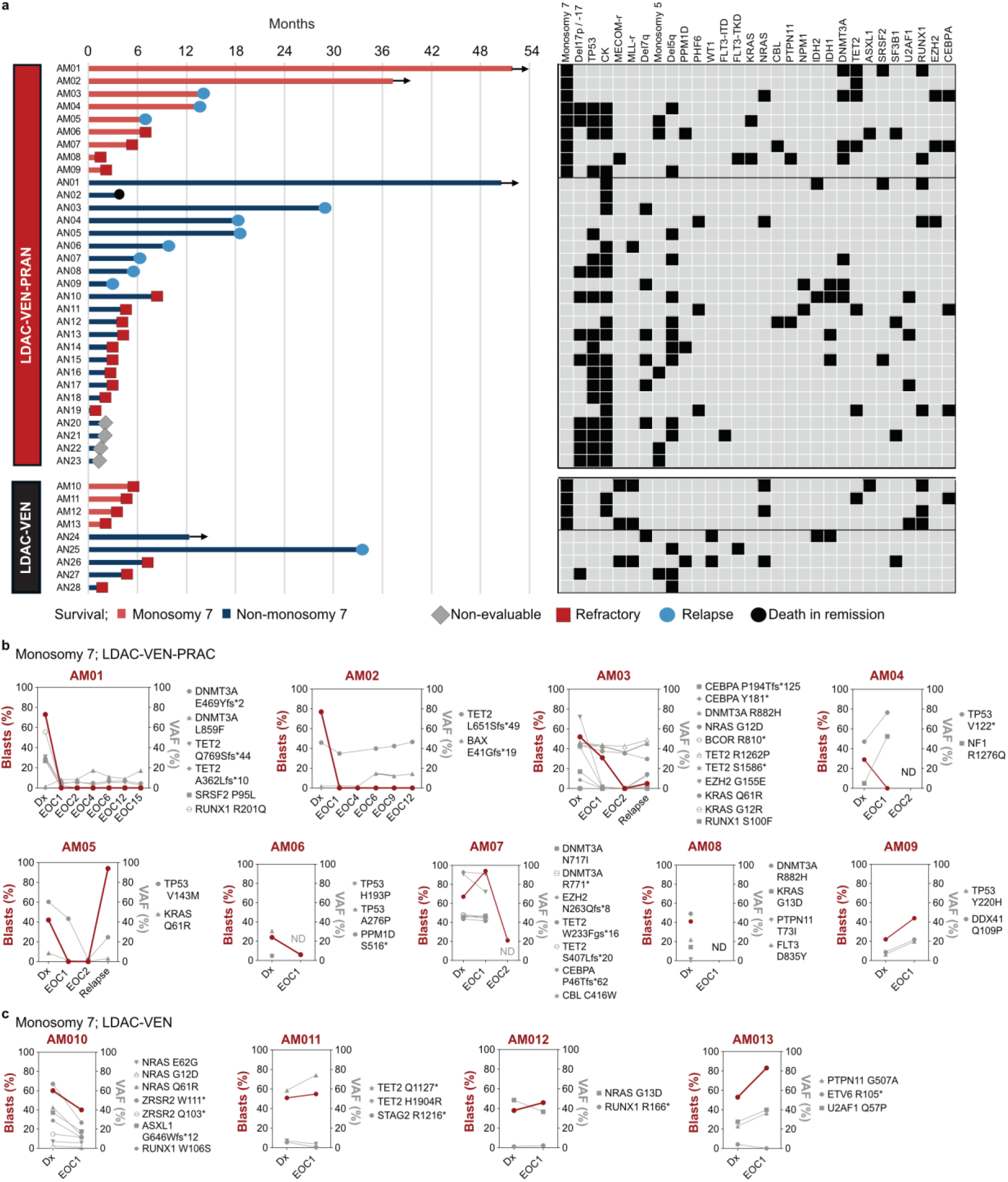
Clinical outcomes of LDAC-venetoclax-pracinostat (LDAC-VEN-PRAC) in high-risk AML. **a**, Swimmer plot of overall survival for patients treated with LDAC-VEN-PRAC (top) or LDAC-VEN (bottom). Each bar represents an individual patient, color-coded by monosomy 7 (red) or non-monosomy 7 (blue). Circles indicate relapse (blue), death in remission (black), squares indicate refractory (red) or non-evaluable (grey). Right: oncoprint summarizing the mutational landscape of individual patients. **b**, Longitudinal plots of blast percentage (red) and variant allele frequency (VAF; grey) for key mutations in each monosomy 7 patient treated with LDAC-VEN-PRAC. ND, not done. **c**, Longitudinal plots of blast percentage (red) and VAF (grey) for key mutations in each monosomy 7 patient treated with LDAC-VEN.

### HDAC inhibition effectively targets monosomy 7 MPP-like AML cells

To determine whether clinical responses to HDAC inhibition were accompanied by depletion of the monosomy 7 progenitor cells during AML therapy, we performed longitudinal single-nuclei profiling of samples collected at screening, end of cycle 1 and 2 (EOC1/EOC2), and, where available, at relapse. In patient AM01, monosomy 7 MPP-like cells were markedly depleted by EOC2 (**Fig. 5B**, **6A,B**), accompanied by a substantial reduction of the *RUNX1*-mutated clone and a durable clinical remission (**Extended Data Fig. S7A**). Similarly, in patient AM03, clinical response was accompanied by depletion of monosomy 7 MPP-like cells at EOC2 (**Fig. 5B**, **6C,D**). These findings are in contrast with the persistence of the MPP-like compartment observed following LDAC-VEN alone (**Fig. 3A-F**), suggesting that addition of pracinostat can facilitate depletion of this therapy-resistant progenitor population. In patient AM07, monosomy 7 MPP-like cells persisted after cycle 1 (EOC1) but were largely extinguished after cycle 2 (EOC2) (**Fig. 5B, Extended Data Fig. S7C,D**). Clonal analysis using scRaCH-seq showed that no single mutation was dominant in the resistant pool after EOC1 (**Extended Data Fig. S7E**). In MPP-like cells, gene set enrichment analysis (GSEA) revealed upregulation of MYC and oxidative phosphorylation pathways at EOC1, followed by downregulation at EOC2 (**Extended Data Fig. S7F,G**), indicating dynamic transcriptional changes accompanying the delayed depletion of this population. Despite the initial depletion of monosomy 7 MPP-like cells in AM03, this population re-emerged at relapse. scRaCH-seq identified clonal recurrence of a *RUNX1*-mutated monosomy 7 MPP-like clone (**Extended Data Fig. S7B**), with GSEA revealing enrichment of stress-response pathways driven by TGF-β, interferon-γ, and TNF-α signaling (**Fig. 6E**). Together, these findings indicate that monosomy 7 MPP-like progenitors were susceptible to HDAC inhibition, with resistance associated with transcriptional reprogramming and acquisition of stress-adapted characteristics.

**Fig. 6:**
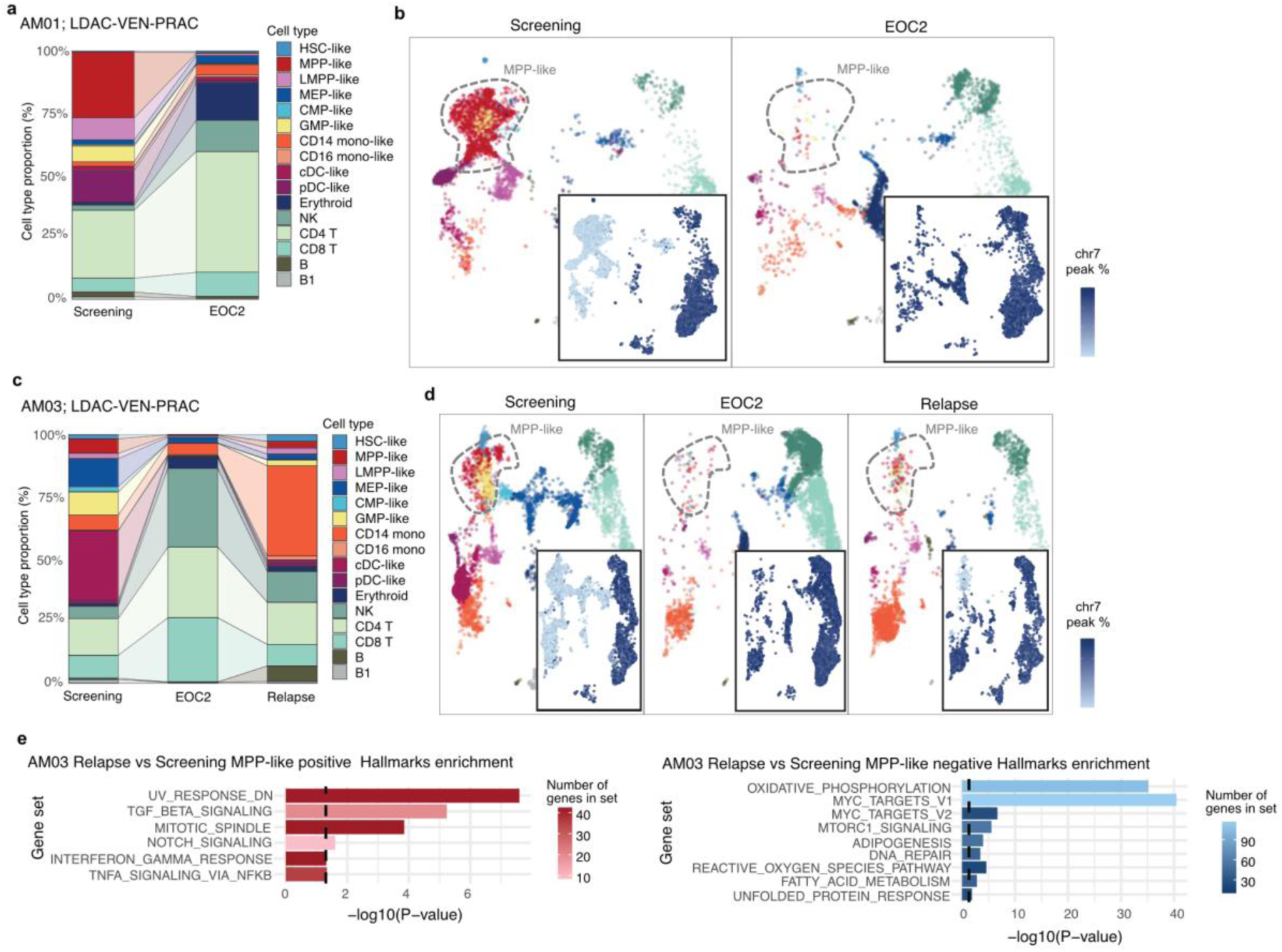
HDAC inhibition depletes monosomy 7 MPP-like cells. **a**, Stacked bar plots showing single-cell composition of bone marrow at screening and end of cycle 2 (EOC2) from patient AM01 treated with low dose cytarabine, venetoclax and pracinostat (LDAC-VEN-PRAC). **b**, UMAP projections of single-cell transcriptomes for AM01 at screening and end of cycle 2 (EOC2). Insets highlight snATAC-seq-derived chromosome 7 peak coverage (blue gradient). **c**, Stacked bar plots of bone marrow composition at screening, EOC2, and relapse from patient AM03 treated with LDAC-VEN-PRAC. **d**, UMAP projections of transcriptomes for AM03 at each time point. Insets highlight snATAC-seq-derived chromosome 7 peak coverage (blue gradient). **e**, Gene set enrichment analysis (GSEA) of MPP-like cells from AM03 comparing relapse versus screening. Left: positively enriched Hallmark pathways. Right: negatively enriched pathways.

## Discussion

The molecular genetics of AML plays a central role in determining clinical prognosis and response to therapy. Since 1964, monosomy 7 has been linked to a spectrum of hematopoietic disorders, including myelodysplastic syndromes and ∼10% of patients with AML^23^. The literature is contentious on whether monosomy 7 should be grouped with del(7q). Many attempts have been made to identify a causative tumor suppressor gene in the common deleted region of 7q, with *EZH2* (7q36.1), *KMT2C* (7q36.1), and *CUX1* (7q22.1) the most prominent candidates. Engineered deficiency of EZH2 and CUX1 has been linked to chemoresistance in association with genotoxic stress^24^. Although most publications support monosomy 7 as having an inferior prognosis compared to del(7q), interpretation has been confounded by frequent co-occurrence of −7/del(7q) with MDS, complex karyotype and/or *TP53* mutation^25–33^. In addition, monosomy 7 is associated with adverse risk EVI1 overexpression, whereas del(7q) may associate with favorable risk t(8;21), inv(16) and t(15;17)^34^.

Here, we re-examine the clinical landscape of the monosomy 7 and del(7q) abnormalities in adult AML, complementing these studies with novel multiome single-nuclei analyses. Our large survey of 208 patients with AML reveal monosomy 7 and del(7q) abnormalities to be mutually exclusive, with *TP53* mutation and CK abnormalities present in approximately 50% of cases. We show that monosomy 7 conferred adverse prognosis in a manner independent of TP53 or CK abnormalities and without positive clinical impact from incorporation of venetoclax into AML therapy. In contrast, when del(7q) was isolated from TP53 and CK abnormalities, prognostic relevance was lost, supporting our conclusion that monosomy 7, but not del(7q) is a key determinant of prognosis in association with this chromosome.

To interrogate the biology of monosomy 7 AML in more detail, we turned to single-nuclei multiome profiling, employing single-nuclei RNA and ATAC-seq to compare the chromatin accessibility and transcriptomic expression profiles of monosomy 7 versus del(7q)/non-monosomy 7 AML cases. Monosomy 7 samples exhibited an enrichment of primitive MPP-like and CMP-like populations, accompanied by cell state-specific transcriptional and epigenetic remodeling that was most prominent within the MPP-like compartment. The enrichment of multipotent progenitor-like cells in monosomy 7 AML concords with prior observations using a bulk transcriptomic profiling approach^35^. Reduced AP-1 activity was observed across monosomy 7 progenitor populations. Rather than solely reflecting impaired myeloid differentiation, this may also contribute to maintenance of an immature leukemic state, consistent with recent work linking reduced AP-1 signaling to a leukemic stem cell (LSC)-associated phenotype^36^. Together, these findings suggest that altered AP-1 activity may contribute to the persistence of the primitive progenitor state in monosomy 7 AML. Consistent with this immature phenotype, analysis of monosomy 7 cases from a recently published AML single-cell atlas similarly showed enrichment of stem/progenitor-like populations^37^. Combined with the persistence of MPP-like cells during venetoclax-based therapy, these findings suggest that this compartment may be enriched for LSCs capable of sustaining disease under therapeutic pressure. However, functional transplantation studies are required to establish leukemia-initiating capacity, and we therefore refer to these cells as MPP-like rather than definitive LSCs.

At the gene level, several candidate genes previously associated with −7/del(7q) AML (*CUX1*^38^, *MLL3*^39^, *SAMD9L*^40^, *EZH2*^41^, *KMT2C*^42^) from bulk analyses showed reduced chromatin accessibility in monosomy 7 MPP-like cells without corresponding changes at the transcriptomic level, highlighting limitations of bulk analytical approaches and the enhanced resolution provided by single-nuclei profiling. Across monosomy 7 AML cases, *STK17A* and *NT5C3A* were consistently downregulated within multiple progenitor-like subsets. Gene targeting studies supported the functional relevance of these genes in mediating resistance to venetoclax and/or cytarabine. *STK17A* (DRAK1) is a member of the death associated protein (DAP) family of serine/threonine protein kinases and involved in pro-apoptotic signaling and reactive oxygen species (ROS) regulation^21,43^. NT5C3A, a cytosolic 5′-nucleotidase, regulates nucleotide metabolism and stress adaptation^22^. However, loss of either gene alone was insufficient to fully recapitulate the resistant phenotype. This is consistent with a model in which chromosome-wide haploinsufficiency, rather than loss of a single gene, cooperates with the altered progenitor cell state to promote therapy resistance in monosomy 7 AML while simultaneously creating therapeutic vulnerabilities.

Recent studies have identified *NAMPT* haploinsufficiency as a therapeutic vulnerability in −7/del(7q) myeloid malignancies, highlighting the potential to exploit consequences of chromosome 7 loss therapeutically^44^. Interestingly, increased sensitivity to NAMPT inhibition was most pronounced in more differentiated CD34^+^CD38^+^ myeloblasts, but not in the less differentiated CD34^+^CD38^−^ compartment^45^. Given that our analyses identified the most prominent epigenetic remodeling within the primitive MPP-like compartment, we instead explored whether this resistant cell state could be targeted through epigenetic modulation. Screening an epigenetic-focused compound library in monosomy 7 AML models identified HDAC inhibitors among the most active compound classes, with activity further enhanced with venetoclax in AML patient samples. Mechanistically, HDAC inhibition induced apoptotic transcriptional programs, including upregulation of the pro-apoptotic mediators *PMAIP1* and *BBC3*, reported to be defective in leukemias with venetoclax resistance^46,47^. Notably, HDAC inhibition also increased AP-1 activity, partially reversing a regulatory feature of the monosomy 7 progenitor state identified by single-cell multiome profiling. Together with the induction of apoptotic pathways, these findings suggest that HDAC inhibition may enhance venetoclax sensitivity through dual effects on cell state and apoptotic competence.

Encouraged by the potential role of pan-HDACi in AML, we initiated a phase 1b clinical trial (ALLG AMLM25) to verify the feasibility of combining HDACi with venetoclax and low-dose cytarabine. As panobinostat was not available for clinical use, pracinostat was selected based on comparable activity against primary AML blasts. The combination of LDAC-VEN-PRAC showed no evidence of dose-limiting toxicity at the highest dose level tested, allowing the study to transition to a phase 2 randomized comparison between LDAC-VEN-PRAC versus LDAC-VEN alone in adverse cytogenetic risk AML ≥60 years. Among those treated with LDAC-VEN-PRAC, monosomy 7 was present in 9/32 patients (28%). The overall response of 56% (including 2 patients with bi-allelic *TP53* defects) contrasted with 0/4 responses in patients receiving LDAC-VEN alone. Although it was intended to enroll a larger cohort of patients to confirm these observations, the negative results of the phase 3 PRIMULA study (azacitidine alone vs combination with pracinostat alone^48,49^) led to further development of pracinostat being halted globally and resulting premature closure of the LDAC-VEN-PRAC study.

Longitudinal single-nuclei multiome analyses of monosomy 7 samples further demonstrated depletion of MPP-like cells in two patients achieving CR with LDAC-VEN-PRAC therapy (AM01 and AM03), whereas no clinical response or eradication of MPP-like cells were observed among 3 monosomy 7 patients who were refractory to venetoclax-LDAC alone. These observations provide clinical support for the ability of HDAC-containing therapy to target the therapy-resistant progenitor compartment identified in our preclinical and single-cell analyses. Remarkably, of the 5 patients with monosomy 7 AML responding to LDAC-VEN-PRAC, two individuals had complete remissions exceeding 3 years in the absence of allogeneic hematopoietic cell transplant, an highly unexpected outcome in this patient population. Although the small patient numbers and premature closure of the study preclude conclusions regarding comparative efficacy, these findings provide clinical proof-of-concept for combined epigenetic and BCL2 targeting in monosomy 7 AML.

In conclusion, monosomy 7 AML has been a clinical enigma for over half a century. Our research confirms monosomy 7 as a distinct clinicopathologic entity, both in terms of single-cell progenitor state, epigenetic and transcriptomic profile and clinically adverse prognostic impact, independent of del(7q), TP53 and complex karyotype abnormalities. Despite failure of elderly patients with monosomy 7 AML +/-*TP53* mutation and complex karyotype to durably respond to venetoclax-based therapy, we provide pre-clinical and clinical evidence supporting a role for combined HDAC and BCL2 targeting to restore apoptotic proficiency and therapeutic vulnerability in drug resistant monosomy 7 progenitors, for which effective treatment options are currently lacking.

## Methods

### Patient data and sample inclusion and ethical approval

For the multicenter, international HOVON-SAKK clinical trials, data from patients aged 18 years or older with AML were included (HOVON42A, HOVON81, HOVON92, HOVON102, HOVON103, and HOVON132). All patients received intensive treatment with two standard 7+3 induction chemotherapy cycles, in combination with either an experimental drug or placebo, followed by risk-adapted consolidation therapy. Patients with favorable-risk disease received consolidation with a third cycle of chemotherapy or an autologous stem cell transplantation, whereas those with intermediate- or adverse-risk disease underwent allogeneic stem cell transplantation. Further details on study design and treatment protocols have been published previously^8–14^. For additional experiments, patient samples from these trials were selected and stratified according to chromosome 7 status. All participants provided written informed consent. The studies were conducted in accordance with the principles of the Declaration of Helsinki.

For the relapsed or refractory AML cohort^20^, data from AML patients who were ineligible for further intensive chemotherapy and received venetoclax in combination with hypomethylating agents as part of the named-patient access program in the Netherlands between January 2019 and September 2023 were included to evaluate outcomes for patients with monosomy 7 and *TP53* mutations. Cytogenetic and molecular abnormalities were determined according to local diagnostic protocols. Aberrations were assessed at diagnosis and at relapse; when analyses were not performed at relapse, data from diagnosis were used. According to the decision of the Medical Ethics Committee of the Amsterdam UMC (approval number 2023.0011), informed consent was not required. Patients alive at the start of the study were contacted and given the opportunity to opt out. The study was performed in accordance with the Declaration of Helsinki.

For sample inclusion, written informed consent was obtained for the collection of peripheral blood (PB) and bone marrow (BM) aspirates in accordance with guidelines approved by the different Australian Institutes human research ethics committees. Mononuclear cells were Ficoll-purified and red cell depleted and cryopreserved for later analysis.

### Phase 1b/2 INTERVENE clinical trial exploring pracinostat in combination with LDAC-VEN

A multicenter, investigator-sponsored, open-label, phase 1b/2 INTERVENE clinical trial was conducted in patients age ≥60 years with newly diagnosed AML considered unfit for intensive chemotherapy (ACTRN12619001655134). Patients with adverse karyotype were enrolled to the adverse stratum between September 2020 and May 2022 across 19 sites in Australia to explore the safety and preliminary efficacy of combining pracinostat to LDAC-VEN. Full eligibility criteria are listed in the supplemental study protocol. An initial safety run-in of 14 patients was conducted to identify the RP2D of LDAC-VEN-PRAC, which transitioned seamlessly to phase 2 with 27 patients randomized in a 2:1 ratio to LDAC-VEN-PRAC or LDAC-VEN doublet (**Supplementary Fig. S6A**).

The adverse study stratum was prematurely closed due to commercial withdrawal of pracinostat development in September 2022, with the triplet assigned patients receiving a minimum of 4 cycles of LDAC-VEN-PRAC before continuing treatment with LDAC-VEN alone from September 2022 onwards. Due to premature closure of this study with insufficient power to address the primary endpoint (complete remission (CR) or CR with incomplete count recovery (CRi) within four cycles of therapy), exploratory safety and efficacy analyses combining phase 1b and 2 patients will be reported in this manuscript. Data cut-off was 27 February 2025.

LDAC, VEN and pracinostat were delivered in a sequential manner, with LDAC and VEN both starting on day 1, followed by pracinostat commencing on day 10 of each cycle. Three dose levels were explored in the safety run-in phase: dose level 1 (n=6) examined LDAC 20mg/m2 SC daily on days 1-10, VEN 400mg PO daily days 1-28 (with dose ramp-up in cycle 1), and pracinostat 45mg thrice weekly from day 10-28. Dose level 2 (n=4) had the same LDAC and pracinostat schedule, but with VEN dosed at 600mg. Dose level 3 (n=4) had the same LDAC schedule, with VEN dosed at 600mg and pracinostat dosed at 60mg. LDAC-VEN doublet was dosed at LDAC 20mg/m2 SC days 1-10 and VEN 600mg PO daily on days 1-28. Dose-limiting toxicities (DLTs) were determined during cycle 1 of the safety run-in, and defined as (1) non-hematological adverse events of grade 3 lasting > 7 days or grade 4 considered at least possibly related to the study drug and not related to AML, or (2) grade 4 neutropenia or thrombocytopenia with a hypocellular bone marrow related to study therapy persisting for > day 42 of cycle 1 and unrelated to persistent myelodysplastic syndrome or AML. Clinical responses were reported in accordance with the definitions in European LeukemiaNet (ELN) 2022^7^.

### Single nuclei multiome (RNA+ATAC) profiling

#### Experimental Procedure

Bone marrow samples were thawed and viable cells were isolated by flow cytometry. The collection tubes were centrifuged at 300 × g for 5 min at 4 °C, and cell pellets were resuspended in Nuclei EZ Lysis buffer (Merck) supplemented with 0.5 U/µL Protector RNase Inhibitor (Roche). Samples were incubated on ice for 3 min, followed by the addition of 1 mL wash buffer (10 mM Tris-HCl, pH 7.5, 10 mM NaCl, 3 mM MgCl₂, 1% BSA, 0.2 U/µL Protector RNase Inhibitor) containing 0.01% digitonin. Samples were centrifuged at 500 × g for 5 min at 4 °C, and the resulting pellets were washed with wash buffer and resuspended in 10x Genomics Nuclei buffer supplemented with 1 mM DTT and 1 U/µL Protector RNase Inhibitor. Nuclei were counted using Trypan Blue on a TC20 automated cell counter (Bio-Rad). Subsequent steps were performed according to the manufacturer’s protocol (10x Genomics Chromium Next GEM Single Cell Multiome ATAC + Gene Expression User Guide, CG000338). For each sample, 10,000 nuclei were targeted with the 10x Genomics Chromium Controller. Libraries were sequenced on the NovaSeq 6000 platform (Illumina), with a target depth of 20,000 reads per nucleus for gene expression libraries and 25,000 reads per nucleus for ATAC libraries.

#### Preprocessing

Raw binary base call (BCL) files were processed with cellranger-arc mkfastq (Cell Ranger ARC v2.0). Publicly available multiome data from bone marrow mononuclear cells (BMMCs) of nine healthy donors^15^ were obtained from NCBI (BioProject PRJNA799242). BAM files were converted to FASTQ using bamtofastq (Cell Ranger v7.1.0). FASTQ files were aligned to the GRCh38 reference genome and subjected to joint cell calling using cellranger-arc count, generating peak/gene-barcode matrices for each sample. Matrices were merged with cellranger-arc aggr, ensuring consistent peak coordinates and unique barcodes across samples. Downstream processing was performed in Seurat (v4.4.0)^50^ and Signac (v1.14.0)^51^. Each sample underwent an independent QC to minimize sample-specific biases. Ambient RNA was estimated using SoupX (v1.6.2)^52^, and doublets were identified with scDblFinder (v1.16.0)^53^, removing cells identified as doublets in both RNA and ATAC. Only cells passing the lower quantile cutoff (quantile_004_percent = “passed”) were retained. Cells were retained if they passed soft thresholds: for ATAC, 300-150,000 counts and 300-50,000 features; for RNA, 200-100,000 counts and 200-6,000 genes. Additional filters excluded cells with >10% MALAT1, >40% ribosomal, >5% mitochondrial reads, >3% overlap with ENCODE blacklist regions, nucleosome signal ≥4, or TSS enrichment ≤3. A cluster-level ±3 median absolute deviation (MAD) filter was further applied to remove low-quality cells^54^.

#### Cell type annotation

After QC, normalization and feature selection, dimensionality reduction were performed. Cell cycle effects were adjusted by regressing only the G2M–S phase score difference. Weighted nearest neighbor (WNN) graphs were constructed, followed by clustering. Annotation combined manual curation with automated classification using SingleR (v2.4.1)^55^ and scGate (v1.6.0)^56^, refined by majority voting, clustree analysis, UMAP visualization, and dot plot visualization of canonical marker genes. This round of annotations was reviewed and finalized by expert curators before merging the objects. The final merged Seurat object comprised ∼130,875 cells. To reduce technical biases, we excluded genes on chromosomes 7, X, and Y, as well as ribosomal (RB), hemoglobin (HB), immunoglobulin (IG), mitochondrial (MT), TCR (TRDV), and MALAT1. Peaks overlapping these features or ±2 kb upstream regions were also removed. Dimensionality reduction (LSI, PCA) and batch correction were performed with Harmony (v1.2.0)^57^. WNN graphs were built with Seurat’s FindMultiModalNeighbors() using dimensions 2–40 (ATAC) and 1–40 (RNA), k = 30. For progenitor subclustering (77,079 cells), corrected embeddings were subset and reclustered using dimensions 2–45 (ATAC) and 1–45 (RNA), k = 100. Clustering was performed with the Louvain algorithm over a range of resolutions, optimized using clustree (v0.5.1)^58^. Annotations from individual-level analyses were incorporated through majority voting to validate assignments, and cluster-specific marker genes were identified using Seurat’s FindAllMarkers() function. Finally, annotations were curated and refined by expert review.

The distinct bimodal distribution of the fraction of chromosome∼7 peaks per cell allowed us to define quantitative classification of monosomy cells in affected samples. To enable comparability between monosomy 7 and non-monosomy 7 AML progenitors, we retained only confidently classified cells based on the fraction of chromosome 7 peaks per cell (>3.7% for AML non-monosomy 7 (AN) and <3.0% for AML monosomy 7 (AM)), excluding cells with intermediate values.

#### Pseudo-bulk analysis

Raw counts were aggregated by donor within each cell type, retaining only donor-cell type combinations with ≥50 cells. For pseudo-bulk RNA, genes were included if they had >10 counts in at least three samples and >100 total counts across all samples. For pseudo-bulk ATAC, peaks were retained if they had >300 counts in at least three samples and >1,000 total counts overall. Differentially expressed genes (DEGs) and differentially accessible regions (DARs) between AN and AM samples were identified using DESeq2 (v1.42.1) and significance was defined as FDR < 0.05.

#### Gene set enrichment analysis

Differential expression across serial time points was assessed for each cell type and each patient using the pairwiseWilcox() function in scran (v1.30.0)^59^. Genes with an adjusted *p*-value < 0.05 and a positive log-fold-change were retained for downstream enrichment analysis. Enrichment was performed using the enricher() function in clusterProfiler (v4.10.0)^60^ against the Molecular Signatures Database (MSigDB) Hallmark gene set collection.

#### Motif enrichment analysis

Motif enrichment between AM and AN samples was assessed for each cell type using 720 human transcription factor binding profiles from the JASPAR R package (v0.99.10; 2024 core non-redundant vertebrate database^61^). Peak counts were converted to motif activity scores with chromVAR (v1.24.0). Differential analysis of gene expression and motif accessibility was performed with the Wilcoxon rank-sum test in presto (v1.0.0), as described in the Seurat vignette. Significant results (adjusted *p*-value < 0.05) were ranked by mean auROC, considering only motifs/transcription factors significant in both RNA and motif analyses.

### Cell culture

Human AML cell lines: UOC-M1, FKH-1, OCI-AML3, EOL1, MOLM13 and NB4 were obtained from DSMZ (Braunschweig, Germany); MV4:11, KG1a, U937 and TF1 were obtained from ATCC (Manassas, VA, USA). All AML cell lines were authenticated using STR profiling (AGRF, Melbourne, Australia). Cell lines are tested regularly for mycoplasma contamination using a commercially available kit (Lonza). UOC-M1 was cultured in McCoy’s 5A (Gibco #16600082) supplemented with 10% heat-inactivated fetal calf serum (FCS; Sigma-Aldrich #F9665) and 1% penicillin/streptomycin (Gibco #15140122) and all other cell lines were cultured in RPMI-1640 medium (Gibco #11875093) supplemented with 10% FCS and 1% penicillin/streptomycin at 37 °C in 5% CO₂.

### CRISPR/Cas9 technology

Virally-delivered CRISPR/Cas9 technology was used to derive gene KO variants of diverse AML cell lines^62^. Multiple single-guide RNAs (sgRNAs) targeting human EIF2AK1, NT5C3A, STK17A and ZNF316 were designed (Integrated DNA Technologies; Supplementary Table S7) and cloned into the lentiGuide-tagBFP vector (Addgene #217007; permits constitutive expression of the sgRNA of interest, with BFP as a reporter)^63^. The sgRNAs targeting human TP53 (Supplementary Table S7) were cloned into FgH1tUTG (Addgene Plasmid #70183) which permits doxycycline-inducible expression of the sgRNA and constitutive expression of a GFP reporter^62^. Cas9-expressing AML cell lines (MOLM13, MV4:11 and OCI-AML3, expressing Cas9-mCherry^64^) were transduced with sgRNA-containing lentivirus by spinfection. Transduction efficiency and knockout population selection were assessed by BFP and mCherry expression using flow cytometry (BD LSRFortessa™), followed by FACS-based enrichment of double-positive populations (BD FACSAria™ II).

### Immunoblot

Total protein lysates were prepared using IPEGAL (Sigma-Aldrich #I3021-50mL) supplemented with the cOmplete™ mini protease inhibitor cocktail (Roche #11836153001). Lysates were subjected to SDS-PAGE and transferred to Immobilon® - FL PVDF Membrane (Millipore #IPFL00010). Membranes were blocked with 2% or BSA and probed overnight with the following antibodies: anti-NT5C3A (Atlas Antibodies #HPA010630) and anti-Actin (Merck Millipore #MAB1501R). After washing, membranes were incubated with IRDye® 680-(LI-COR #926-32220) and 800CW-conjugated secondary antibodies (LI-COR #926-32211) and detected using the ChemiDoc MP Imaging System (Bio-Rad).

### RNA isolation and quantitative RT-PCR

Total RNA was extracted using TRIzol® Reagent (Invitrogen, Cat. #15596018) following the manufacturer’s instructions. cDNA was synthesized from 5 μg RNA using the SuperScript™ III First-Strand Synthesis System with random hexamers (Thermo Fisher Scientific, Cat. #18080-051). Quantitative PCR was performed using TaqMan™ Fast Advanced Master Mix (Thermo Fisher Scientific, Cat. #4444556) and TaqMan Gene Expression Assays Hs00270504_m1 (target) and Hs02786624_g1 (housekeeping control; Thermo Fisher Scientific, Cat. #4448892 and #4453320, respectively). Reactions were run on a LightCycler 480 Instrument II (Roche) under the following conditions: 95 °C for 20 s, followed by 40 cycles of 95 °C for 1 s and 60 °C for 20 s. Relative gene expression was determined using the ΔΔCt method normalized to the housekeeping control.

### In vitro drug assays

For cell lines, drug sensitivity to venetoclax (Active Biochem #0111-V-3579-500mG), cytarabine (Selleckchem #S1648) MCL1-I (S64583; Active Biochem #A-6044), S55746 (Selleckchem #S8759), panobinostat (Selleckchem #S1030), pracinostat (Selleckchem #S1515), or their combinations was assessed using the CellTiter-Glo assay (Promega #G9243). Cells were plated at 2,000 cells/well in white flat-bottom 96-well Optiplates (ThermoFisher #236105) and treated with 6-point 1:10 serial dilutions of each drug starting at 10 μM. Viability was measured 24 or 48 h post-treatment according to the manufacturer’s instructions. Luminescence was detected with a GloMax® Discover microplate reader (Promega) and normalized to DMSO-treated controls. Half-maximal inhibitory concentration (IC_50_) values were calculated using nonlinear regression in Prism 9 (GraphPad Software).

Primary bone marrow samples were thawed and resuspended in culture medium (RPMI-1640 (Gibco) supplemented with 15% FBS (v/v)) and plated at 1-2.5 × 10⁵ cells/well in 96-well U-bottom plates. Venetoclax, panobinostat and pracinostat were tested individually or in combination using 6-point 10 fold serial dilutions starting at 10 µM. Cells were incubated at 37 °C for 48 h, then stained with CD45-APC-H7 (BD Biosciences, #560178), CD20-V450 (BD Biosciences, #560353), CD3-APC (BD Biosciences, #555335), and propidium iodide (PI, Sigma, cat #P4864) or SYTOX Blue Dead Cell Stain (ThermoFisher #S34857) for viability discrimination. Flow cytometry was performed using either an LSR-Fortessa™ (BD Biosciences) or iQue® (Intellicyte) and analyzed using either FlowJo (Treestar) or FlowLogic (Inivai Technologies) software. Cell viabilities were normalized to vehicle control (DMSO) and Prism software (GraphPad) was used to visualize and calculate IC_50_. The caspase inhibitor QVD-OPh hydrate (Sigma-Aldrich) was used at a concentration of 50μM 1 hour prior to drug treatment.

### In vitro cell growth competition assays

Cas9-expressing control cells and BFP⁺ Cas9-expressing knockout cells were mixed at a 1:1 ratio and seeded into 6-well plates. Cultures were treated with 10 nM venetoclax, 100 nM cytarabine or DMSO, and the relative proportions of viable BFP⁻ and BFP⁺ cells were assessed on days 0, 3, 7, 10, and 14 by flow cytometry using LSRFortessa™ (BD Biosciences).

### High-throughput drug screen

High-throughput drug screens were performed in collaboration with the high-throughput screening facility of the Princess Máxima Center. The epigenetic compound library (MedChemExpress #HY-L005), containing 918 epigenetic compounds (Supplementary Table S5), was screened in UOC-M1 and FKH-1 AML cell lines. Cells were plated at 1,100 cells/well in flat clear bottom black 384-well plates (Corning® #3764) using a multidrop reagent dispenser (ThermoFisher Scientific). Compounds from the epigenetic library were added using an Echo 550 dispenser to yield final concentrations of 0.1 and 100 nM. Cells exposed to DMSO alone served as the negative control, while treatment with 10 µM staurosporine was included as a positive control. Viability was measured 72 h post-treatment according to the manufacturer’s instructions. Luminescence was detected with a GloMax® Discover microplate reader (Promega) and normalized to DMSO-treated controls. Following high-throughput drug screening, the data is normalized to the DMSO-treated cells (defined as 100% viability) and the empty controls (defined as 0% viability). Empty wells were used for background correction, and viability was calculated per well as the background-corrected signal divided by the mean signal of the DMSO-treated wells on the same plate, multiplied by 100. Quality of the screens was approved after assessment of the cell growth, the negative (DMSO-treated and untreated cells), positive (staurosporine), and empty controls.

### Caspase activation assay

Caspase activation was assayed using the Caspase-Glo® 3/7 Assay (Promega) according to the manufacturer’s instructions. Luminescence was measured 1 hour after applying the substrate using the FLUOstar OPTIMA Microplate Reader (BMG Labtech).

### Patient-derived xenograft (PDX) models

All animal studies were conducted in accordance with institutional guidelines and approved by the Alfred Medical Research and Education Precinct Animal Ethics Committee (protocol E/1713/2017/M). NOD.Cg-Rag1tm1Mom Il2rgtm1Wjl Tg(CMV-IL3, CSF2, KITLG)1Eav/J (NRG-SG3) mice were obtained from The Jackson Laboratory (Bar Harbor, ME, USA). 1 × 10⁶ primary AML blasts were injected intravenously into NRG-SGM3 mice. Engraftment was monitored by peripheral blood (PB) flow cytometry for human CD45⁺ cells. Upon engraftment, mice were randomized to treatment with venetoclax (100 mg/kg by daily oral gavage, Monday–Friday; formulated in PEG400:ethanol:Phosal 50 PG at 30:10:60), panobinostat (10 mg/kg intraperitoneally, Monday/Wednesday/Friday, dissolved in D5W), or S55746 (100 mg/kg, oral gavage, Monday–Friday; formulated in PEG400:ethanol:H₂O at 40:10:50). Control mice received vehicle. After 2 weeks of treatment, engraftment was quantified by flow cytometry of PB and bone marrow (BM), and sternal BM sections were processed for histopathology.

#### Flow cytometry

Leukemic burden in xenograft studies was assessed on BD LSR II™, LSRFortessa™, or FACSCanto II™ cytometers. Single-cell suspensions were prepared, treated with red blood cell lysis buffer (156 mM NH₄Cl, pH 7.4), and washed with FACS buffer (PBS + 2% FBS + 0.02% NaN₃). Cells were pre-incubated with rat IgG (100 µg/mL, Sigma-Aldrich, #I8015) to block nonspecific binding, then stained for 30 min at 4 °C with the following antibodies: anti-human CD45 (Beckman Coulter, clone J33), anti-mouse CD45 (BD Pharmingen, clone 30-F11), anti-human CD3 (BD Pharmingen, clone UCHT1), and anti-human CD33 (BD Pharmingen, clone WM53). Data were analyzed using FlowJo v10 (BD Biosciences).

#### Immunohistochemistry

Mouse sternums were harvested, fixed in 10% neutral-buffered formalin, paraffin-embedded, and sectioned. Hematoxylin and eosin (H&E) staining was performed to assess cellularity and leukemic infiltration. For immunohistochemistry, sections were stained on a Dako Autostainer Plus with the following antibodies: anti-human CD45 (Dako, #M0701), anti-human CD3 (Dako, #GA50361), anti-myeloperoxidase (MPO; Dako, #GA51161), and anti-human CD20 (Dako, #GA60461). Images were acquired using an Axiocam MRc5 (Zeiss) and processed with AxioVision software. High-resolution slide scans were generated using an Aperio ScanScope (Leica Biosystems).

### Bulk RNA-sequencing

Cells were pre-treated with 50 µM Q-VD-OPh for 2 h prior to treatment with 10nM Panobinostat or 100nM Pracinostat. After 48 h, viable cells were flow sorted and total RNA was prepared from three independent replicates using TriZol (Invitrogen) following manufacturer’s protocol. mRNA capture was performed using the KAPA mRNA Hyperprep (Roche # 08098115702). Sequencing was carried out on the Illumina NovaSeq 500 platform. The RNA-seq data was aligned and a count matrix was generated with Rsubread (v2.0.6). Prior to differential expression analysis, genes with low counts were filtered using filterByExpr from the edgeR (v 4.2.1) package. Normalization was done with the Trimmed Mean of M-values (TMM) method using edgeR. Differential analysis and Gene Ontology (GO) enrichment was tested using limma (v3.60.4) with voom and goana. Specific gene set enrichment test was performed using fgsea (v1.30.0) on AP1 target genes (accessed from GSEA, M10220).

### Bulk ATAC-sequencing

Cells were pre-treated in three independent replicates with 50 µM Q-VD-OPh for 1 h prior to treatment with 10nM Panobinostat or 100nM Pracinostat. After 48 h, ATAC-seq libraries were generated from 50,000 flow-sorted cells using the Omni-ATAC protocol. Transposed DNA was purified with the MinElute Reaction Cleanup Kit (Qiagen) and amplified using NEBNext High-Fidelity 2× PCR Master Mix (NEB). Libraries were purified with AMPure XP beads (Beckman Coulter), quantified by Qubit (ThermoFisher), and quality-checked on an Agilent TapeStation. Sequencing was performed on the NovaSeqXPlus with 50 bp paired-end reads. Prior to alignment, reads were trimmed using sickle (v0.7.0) to remove low quality bases on both ends of the reads. Adaptors were trimmed during alignment of reads with bowtie2 (v2.5.3) to the human genome hg38, with at least 97% of fragments successfully mapped. The resulting bam files were then filtered for mtDNA reads, deduplicated using samtools (v1.20). Deduplicated bams were then sorted and indexed, and peaks were called with macs2 (v2.2.9.1).

A consensus peak set was called using GenomicRanges (v1.56.1). Differential accessibility analysis was then conducted using limma (v3.60.4), with voomWithQualityWeights. Motif enrichment analysis was performed with HOMER (v5.1) to search for known motif enrichments from 472 known motifs.

### Bulk DNA NGS

Genomic DNA was extracted from thawed bone marrow or peripheral blood cryopreserved mononuclear cells or cell pellets using the DNeasy Blood & Tissue Kit (QIAGEN) according to the manufacture’s protocol. Targeted enrichment NGS was performed using the KAPA HyperCapture (Roche) protocol with a custom KAPA probe panel covering 48 genes implicated in myeloid leukemia (Supplementary Table S8). Multiplexed libraries were sequenced on an Illumina NextSeq sequencer to produce 150 bp reads. Somatic variants were called using the DRAGEN Enrichment application in Illumina BaseSpace with alignment to the hg19 reference genome. Variants were annotated in Agilent Alissa Interpret (minimum 100X coverage, 1% VAF) and confirmed in IGV (v2.19.6).

### Single cell Rapid Capture Hybridization sequencing (scRaCH-seq) profiling

#### Experimental Procedure

Stored 10x Genomics Multiome cDNA was amplified as previously described^19^. Amplified cDNA (1.5 µg) together with blocking oligonucleotides was dried and resuspended in hybridization buffer (Integrated DNA Technologies, IDT) containing a custom probe panel targeting 31 genes (Supplementary Table S9). Hybridization was performed for 16 h, and probes were captured using the xGen Lockdown Hybridization and Wash Kit (IDT). Captured cDNA was amplified using the primers PR1 (5′-CTACACGACGCTCTTCCGATCT-3′, 10 µM) and TSO-p1 (5′-TGGTATCAACGCAGAGTACATGGG-3′, 10 µM). Libraries were prepared with the Oxford Nanopore Technologies (ONT) SQK-NBD114.24 Native Barcoding Kit 24, and five scRaCH-seq libraries (200 fmol each) were loaded onto a PromethION R10.4.1 flow cell for sequencing.

#### Analysis

Long-reads from scRaCH-seq were processed using the FLAMES (v2.1.0) pipeline^65^, using the GRCh38 reference genome and GENCODE human annotation version 33. Allele UMI counts were obtained using the sc_mutations function from FLAMES, and cells with at least 2 UMIs supporting the mutant allele were genotyped as mutant for that locus, whereas cells with all UMIs supporting the reference allele were genotyped as reference for that locus.

## Statistics

Survival analyses were performed using R (version 4.2.3) and RStudio (version 2024.4.0.735). For the HOVON-SAKK trials, OS was defined as the time from diagnosis to death from any cause. For the R/R AML cohort treated with venetoclax, OS was defined as the time from initiation of venetoclax treatment to death from any cause, and EFS as the time from treatment initiation to non-response (as determined by bone marrow assessment), relapse, or death. Survival curves were estimated using the Kaplan–Meier method and compared using the log-rank test. All P values were two-sided, and values <0.05 were considered statistically significant.

## Data Availability

All raw sequencing data generated in this study have been submitted to the European Genome-phenome Archive (EGA; https://ega-archive.org/) under accession number EGAD50000002359.

The single-cell analysis code is available at https://github.com/GhamsariReza/AML_MonosomyVII_Project

## Acknowledgements

We thank all patients, and their families, site investigators (including Edward Morris, Blake Hsu, Shaun Fleming, Paul Marlton, Chun-kei-kris Ma, Julian Cooney, Ashanka Baligaswatte, Hannah Rose, Carolyn Grove, Shuh Ying Tan, Nada Hamad), study staff, trial management committee, Australasian Leukaemia Lymphoma Group staff (especially Kate Mason), correlative study laboratory staff for participation in this study on behalf of the Australasian Leukaemia Lymphoma Group. The research being a cooperative trial group study lead by Australasian Leukaemia and Lymphoma Group (ALLG), as ALLG AMLM25. This trial was principally supported by a grant from the Medical Research Future Fund (APP1169950) with pracinostat provided by Helsinn and venetoclax generously provided by AbbVie. We thank Farid Elcure Alvarez, Femke Poland, Stephen Wilcox, Sarah MacRaild, Helen Mitchell, the WEHI SCORE team and core facilities (Genomics) for their support. We also acknowledge the Alfred Research Alliance Animal Services, Flow Cytometry Core Facility, Genomics Facility, and the Monash Histology Platform for their support and expertise. We appreciate the support given by the High Throughput Screening Facility in the Princess Máxima Center. The research was supported in part by grants and fellowships from National Health and Medical Research Council of Australia: Synergy 2011139 to A.H.W.; Ideas Grant 1162809 to A.H.W., Ideas Grant 2013478 to R.T.; Investigator 2017257 to M.E.R. The Australian Research Council Discovery Project 200102903 to M.E.R., Leukaemia Foundation grant 2012526 to R.T., the Chan Zuckerberg Initiative DAF an advised fund of Silicon Valley Community Foundation; grant number 2019-002443 to M.E.R., the Amsterdam UMC Fellowship to R.T., the European Research Council Starting Grant; 101117435 SC-Plasticity to R.T., an European Hematology Association (EHA) Advanced Research Grant to R.T., an Alfred Hospital Trusts Seeding Grant (AS16025) to J.S. and an equipment grant from the Australian Cancer Research Foundation. R.G. was supported by the Australian government Research Training Program (RTP) scholarship and partially funded by a PhD top-up scholarship from the Engineering Top-Up Award (ETA), School of Biomedical Engineering, UNSW, Sydney, Australia, and a Tour de Cure PhD grant. C.C.C. was supported by the Monash Partners STAR Clinician Fellow program. T.R. was supported by the Amsterdam UMC MD/PhD scholarship.

## Authorship contributions

R.G., J.M.S., C.C.C., L.B., M.E.R., A.H.W., and R.T. devised the research strategy; R.G., C.W., M.J., and M.van L. performed computational analyses; J.M.S., L.B., J.S.J., G.P., and V.L. performed experiments; T.R. analyzed the HOVON data; R.G., N.S.A., P.J.M.V., B.L., G.J.O., D.C.de L., and R.T. curated and provided data; R.M.K. and D.R. processed and provided samples; C.C.C. and A.H.W. designed the study and conducted the trial; D.H., A.E., and A.B. recruited and treated patients and supported trial conduct; J.R. performed statistical analyses; R.G., J.M.S., C.C.C., L.B., A.C.P., H.A.R., D.C.de L., M.E.R., A.H.W., and R.T. interpreted the results; M.E.R., A.H.W., and R.T. co-supervised the research; A.H.W. and R.T. wrote the manuscript; and R.G., J.M.S., C.C.C., L.B., C.W., T.R., and M.E.R. edited the manuscript.

---

**Extended Data Fig. S1:**
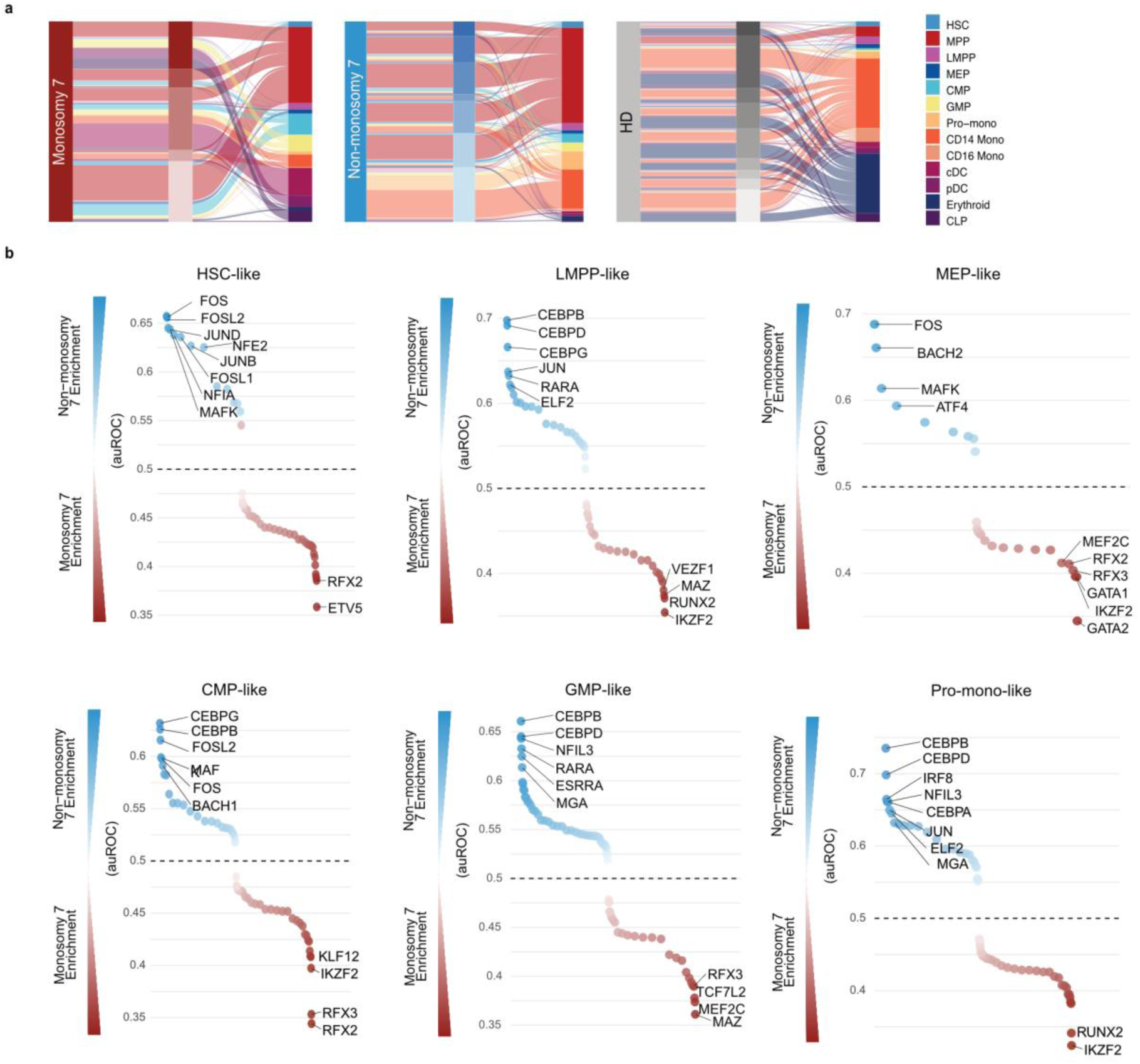
Lineage-specific epigenetic changes in monosomy 7 AML. **a,** Sankey plots showing the distribution of myeloid cell states across healthy donors (HD; grey), non-monosomy 7 AML (blue), and monosomy 7 AML samples (red). **b,** Rank plot of transcription factor (TF) candidates integrating RNA expression and chromVAR motif accessibility in monosomy 7 versus non-monosomy 7 in HSC-like, LMPP-like, MEP-like, CMP-like, GMP-like and Pro-mono-like populations.

**Extended Data Fig. S2:**
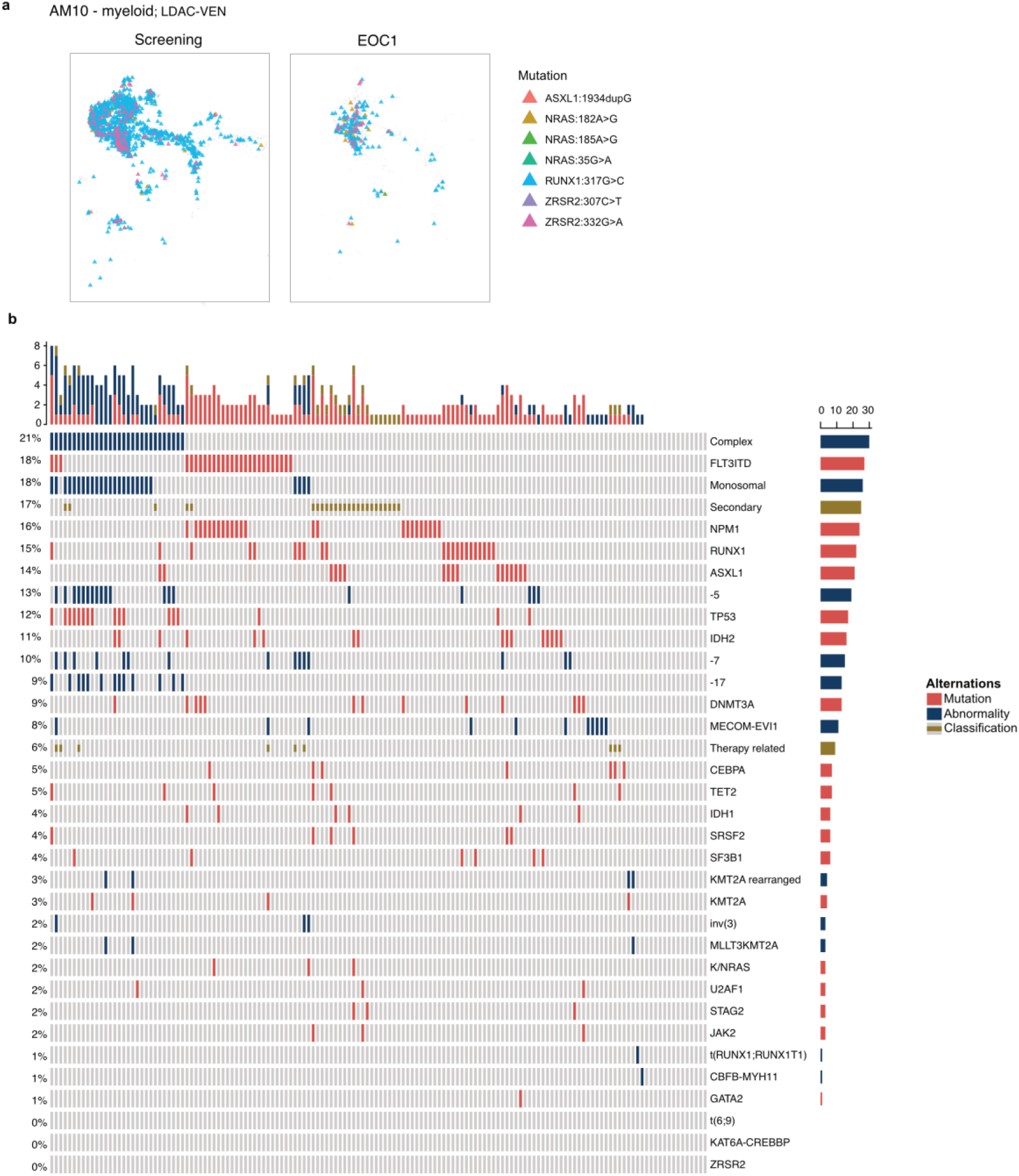
Monosomy 7 is associated with poor outcomes in venetoclax-based therapy. **a**, UMAP projections of myeloid-lineage cells from patient AM10 at screening and end of cycle 1 (EOC1) during LDAC-venetoclax therapy. Individual cells are color-coded by mutations detected using scRaCH-seq. **b,** Oncoprint of genomic alterations in the venetoclax-treated cohort. Each column represents one patient; each row indicates a gene, cytogenetic abnormality, or classification. Alterations are color-coded by type: red for mutations, blue for chromosomal abnormalities, and light brown for classification features. Top bar chart shows the number of alterations per patient; right bar chart shows the frequency of each alteration across the cohort.

**Extended Data Fig. S3:**
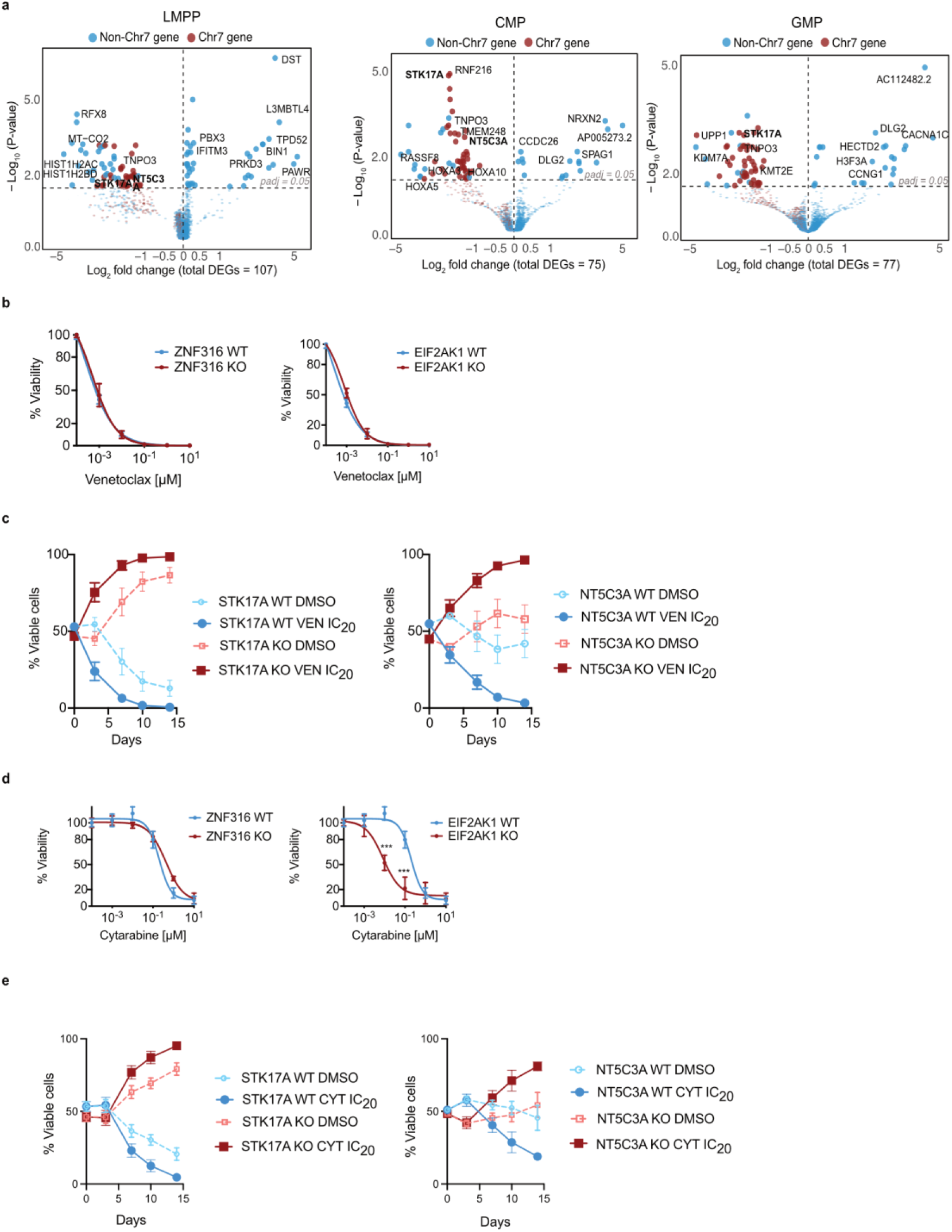
*STK17A* or *NT5C3A* loss allows AML cells to rapidly escape sub-optimal BCL2 inhibition. **a,** Volcano plots showing differentially expressed genes (DEGs) between monosomy 7 and non-monosomy 7 samples for LMPP-like, CMP-like, and GMP-like populations. Chromosome 7 genes are highlighted in red. **b,** Dose-response curves of *ZNF316* and *EIF2AK1* knockout (KO; red) versus wild-type (WT; blue) MV4:11 cells treated with venetoclax (0-10 μM, 24 h). Cell viability was assessed by CellTiter-Glo. Data shown are means ± SD of 4 independent experiments. **c**, The outgrowth of *STK17A* and *NT5C3A* knockout (KO; red) MV4:11 cells seeded in a 50:50 ratio with wild-type (WT; blue) cells treated continuously with an IC_20_ (10 nM) dose of venetoclax (or control DMSO treated) was monitored by flow cytometric analysis in viable cells (Sytox Red-negative). Data shown are means ± SD of 3 independent experiments. **d,** Dose-response curves of *ZNF316* and *EIF2AK1* knockout (KO; red) versus wild-type (WT; blue) MV4:11 cells treated with cytarabine (0-10 μM, 48 h). Cell viability was assessed by CellTiter-Glo. Data shown are means ± SD of 3 independent experiments. **e**, The outgrowth of *STK17A* and *NT5C3A* knockout (KO; red) MV4:11 cells seeded in a 50:50 ratio with wild-type (WT; blue) cells treated continuously with an IC_20_ (100 nM) dose of cytarabine (or control DMSO treated) was monitored by flow cytometric analysis in viable cells (Sytox Red-negative). Data shown are means ± SD of 3 independent experiments.

**Extended Data Fig. S4:**
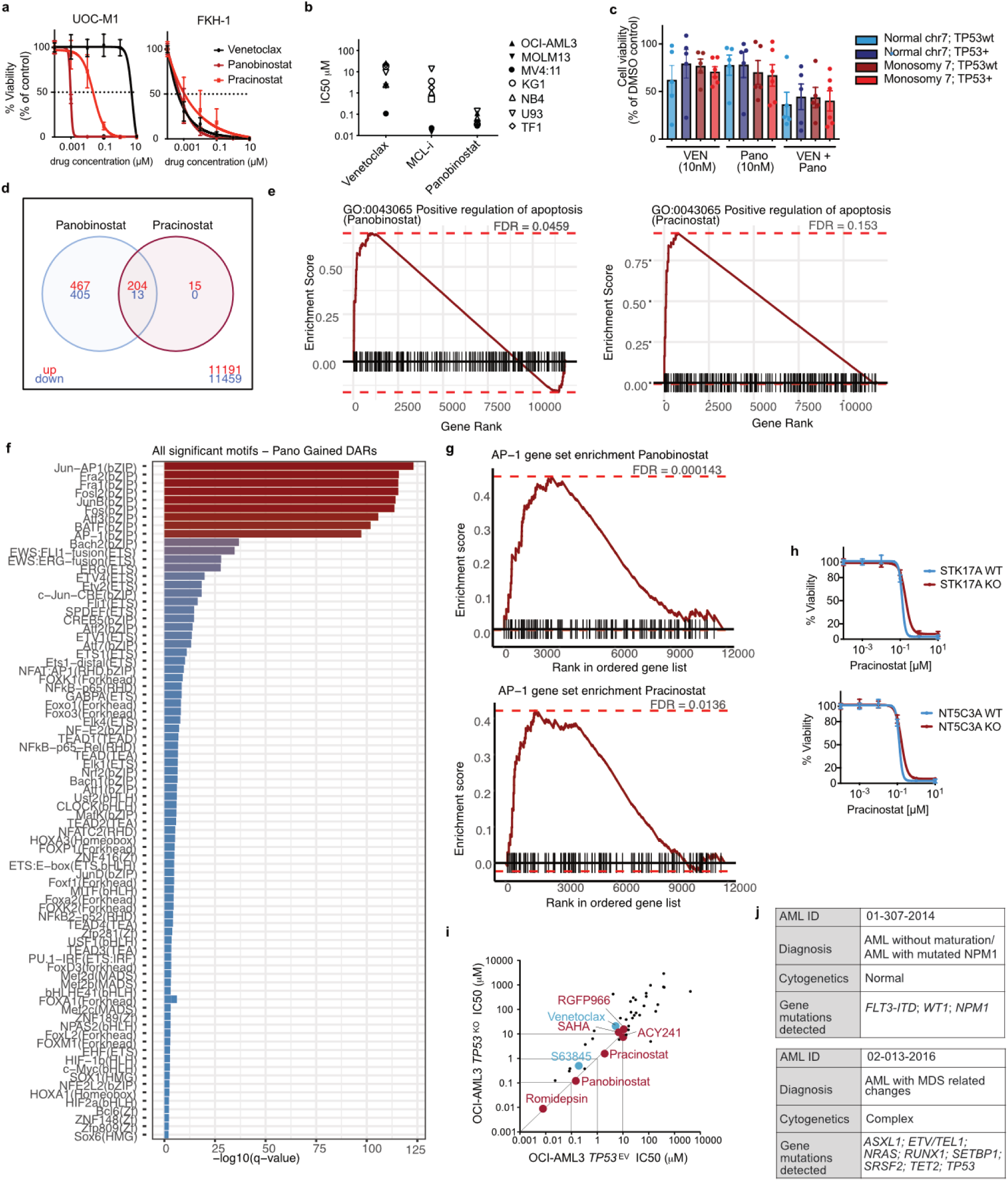
HDAC inhibitor sensitivity and associated transcriptional and epigenetic remodeling in AML. **a,** Dose-response curves for UOC-M1 and FKH-1 cell lines treated with increasing concentrations of venetoclax, panobinostat and pracinostat (0-10 μM, 48 h). Cell viability was measured by CellTiter-Glo after 24 hours. Data shown are means ± SD of ≥3 independent experiments. **b,** Median IC50 dose for panobinostat across seven AML cell lines compared to venetoclax and S63845 (MCL-1 inhibitor). **c,** Viability of primary AML samples with different TP53 and chromosome 7 statuses following 48 h treatment with venetoclax (VEN, 10 nM), panobinostat (Pano, 10 nM), or the combination. Data shown as mean ± s.d. **d,** Venn diagram showing overlapping genes up- and down-regulated by panobinostat and pracinostat (adjusted *P* < 0.05). **e**, Gene set enrichment analysis (GSEA) of RNA-seq data from UOC-M1 cells treated with panobinostat (left) or pracinostat (right), showing enrichment of the Gene Ontology (GO) term positive regulation of apoptotic process (GO:0043065; FDR = 0.0459 and 0.153, respectively). **f,** Transcription factor motif enrichment analysis of genomic regions gaining chromatin accessibility following panobinostat treatment of UOC-M1 cells. Bars represent enrichment significance (−log₁₀(*q* value), with the most significantly enriched motifs highlighted in red. **g,** GSEA of AP-1-associated transcriptional signatures in UOC-M1 cells following panobinostat (top) or pracinostat (bottom) treatment (FDR = 0.000143 and 0.0136, respectively). **h**, Dose-response curves of *STK17A* and *NT5C3A* knockout (KO; red) versus wild-type (WT; blue) MV4:11 cells treated with pracinostat (0-10 μM, 24 h). Cell viability was assessed by CellTiter-Glo. Data shown are means ± SD of 3 independent experiments. **i,** Median inhibitory concentration (IC50) for 50 compounds, based on flow cytometry of viable cells (SytoxBlue negative) following 48 hours of treatment. IC50 values of OCI-AML3 wild-type TP53 knockout cells are shown. Histone deacetylase inhibitors (HDACi) are highlighted in red. Data points represent the mean of three replicate experiments. **j,** Summary of clinical and molecular features for two AML samples (01-537-2012, 02-013-2016) used in the PDX model (Fig. 4I).

**Extended Data Fig. S5:**
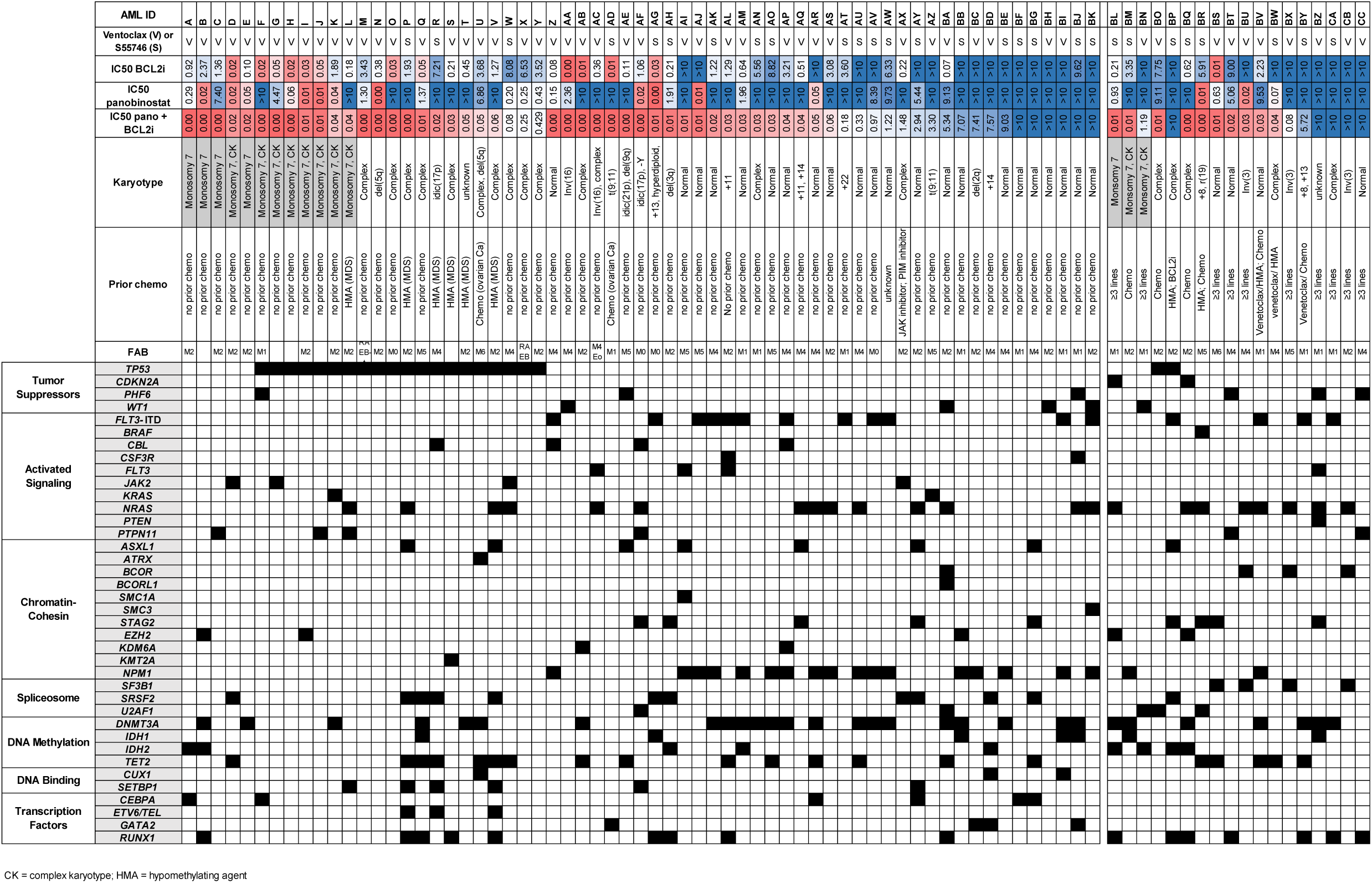
Mutational profiling of primary AML. Targeted deep sequencing of primary AML samples. Blacked-out squares indicate the presence of mutations associated with tumor suppressors, activated signaling, chromatin stability, splicing, DNA methylation and binding, and transcription factors. Samples are separated by newly diagnosed or relapsed/ refractory cases. Monosomy 7 is indicated by grey shading and any prior treatment is noted. Sensitivity of samples, by IC50 values (in μM), to either single agents or combinations (at 1:1 ratio) as indicated.

**Extended Data Fig. S6:**
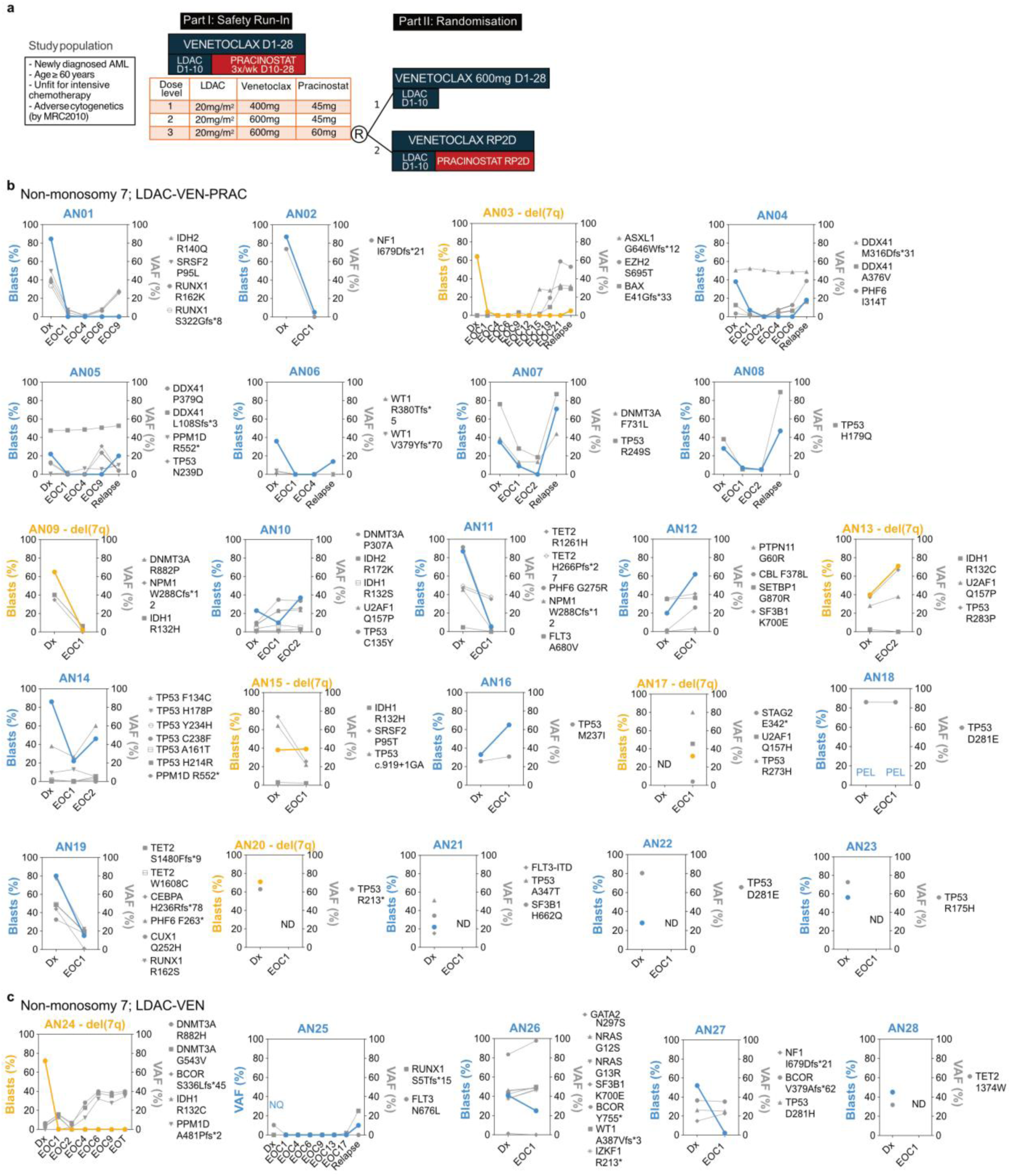
Clinical outcomes of the INTERVENE trial. **a**, Schematic of the INTERVENE trial design showing treatment arms for low dose cytarabine, venetoclax and pracinostat (LDAC-VEN-PRAC) and LDAC-VEN, including dosing schedules for LDAC, VEN, and PRAC. **b**, Longitudinal plots of blast percentage (blue; normal chr 7, yellow; del(7q)) and variant allele frequency (VAF; grey) for key mutations in non-monosomy 7 patients treated with LDAC-VEN-PRAC. ND; not done. PEL; pure erythroid leukemia, **c**, Longitudinal plots of blast percentage (blue; normal chr 7, yellow; del(7q)) and variant allele frequency (VAF; grey) for key mutations in non-monosomy 7 patients treated with LDAC-VEN. ND, not done. NQ, not quantifiable.

**Extended Data Fig. S7:**
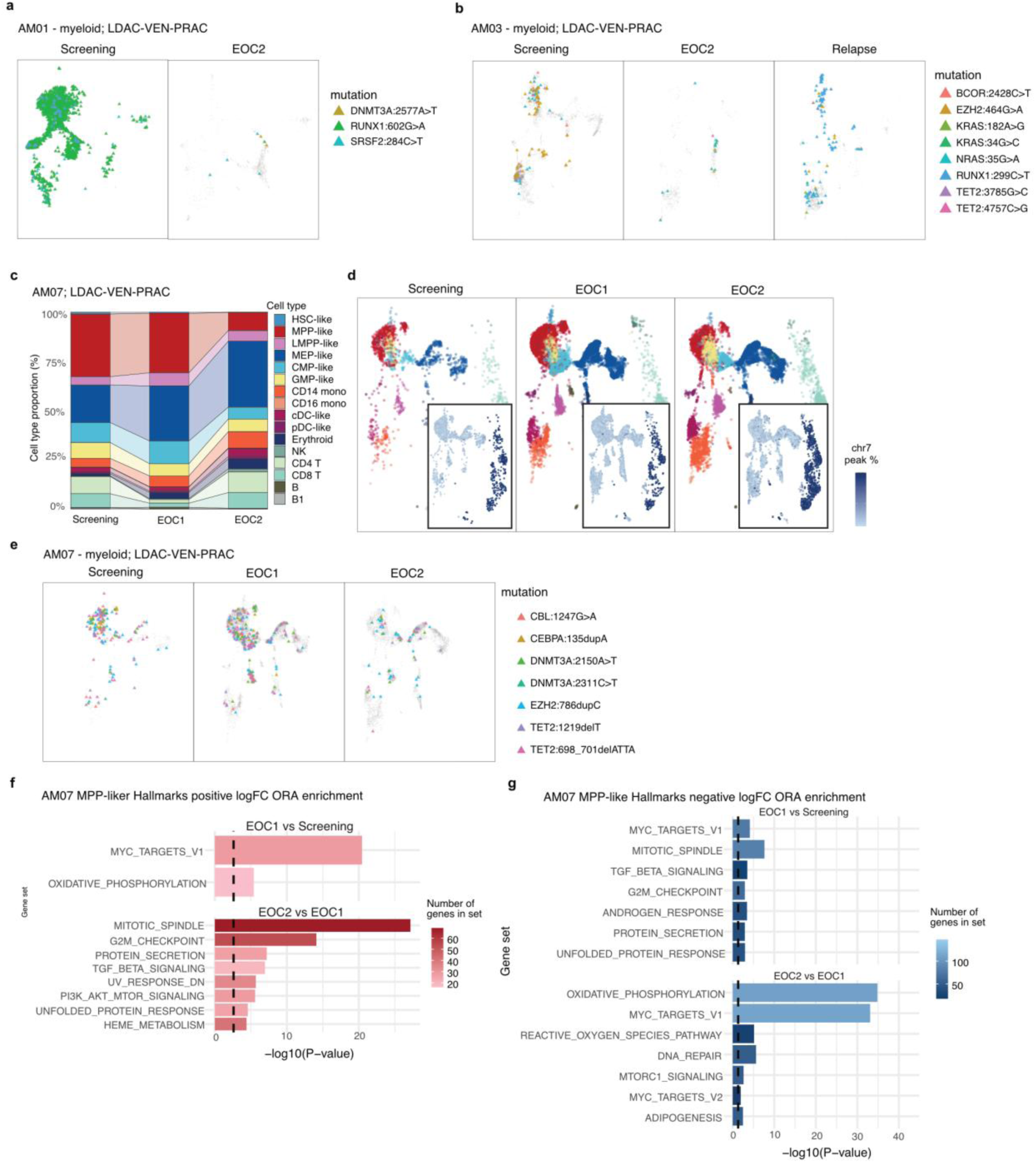
Longitudinal single-cell profiling reveals dynamic transcriptional reprogramming of monosomy 7 MPP-like cells under LDAC-VEN-PRAC therapy. **a,** UMAP projections of myeloid cells from patient AM01 at screening and EOC2, color-coded by detected mutations. **b,** UMAP projections of myeloid cells from patient AM03 at screening, EOC2, and relapse, showing detected clonal mutations. **c,** Stacked bar plots showing single-cell bone marrow composition from patient AM07 at screening, end of cycle 1 (EOC1), and end of cycle 2 (EOC2) during low dose cytarabine, venetoclax and pracinostat (LDAC-VEN-PRAC) treatment. **d,** UMAP projections of single-cell transcriptomes from AM07 at each time point, with insets highlighting snATAC-seq–derived chromosome 7 peak coverage (blue gradient). **e,** UMAPs of myeloid-lineage cells from AM07 showing mutations detected by scRaCH-seq. **f,g,** Gene set enrichment analysis (GSEA) of MPP-like cells from AM07. **f,** Positively enriched Hallmark pathways comparing EOC1 versus screening and EOC2 versus EOC1. **g,** Negatively enriched Hallmark pathways for the same comparisons.

